# Tumours in their developmental context: the Central Nervous System Tumour Anatomy Database

**DOI:** 10.64898/2026.11.30.26369305

**Authors:** Luis Padevit, Cedric Payer, Kevin Zanon, Vinzent L. Lindemann, Krishna Ranjith Kadali, Miles Burri, Francesca Serra, Jeanne Weltert, Luca Zanuttini, Giulia Senn, Daniel Chiang, Alexandros Liatsos, Carlo Serra, Niklaus Krayenbühl, Benjamin Beyersdorf, Emanuel Wicki, Michael Weller, Luca Regli, Kevin Akeret

**Author notes:** **Corresponding author**: Kevin Akeret, MD, PhD, Department of Neurosurgery, nous laboratory (www.nouslab.ch), Clinical Neuroscience Centre, University Hospital and University of Zurich Rämistrasse 100, CH-8091 Zurich, Switzerland.

## Abstract

Tumours of the CNS appear to follow the developmental organisation of the brain, yet existing neuro-oncological databases capture tumour anatomy only coarsely and without reference to brain ontogeny. Here, we present the design and methodology of the CNS Tumour Anatomy Database (CTADb), a web-based longitudinal registry that documents each CNS tumour within the ontogenetic architecture of the brain. Established as an ambispective cohort at a tertiary neurosurgical referral centre and designed for multicentre international expansion, it includes patients with histopathologically confirmed cranial and spinal neuroepithelial tumours, metastases, primary CNS lymphomas, meningiomas and pituitary neuroendocrine tumours (pitNETs). Clinical, radiological, surgical, histomolecular and therapeutic data are recorded at each clinical encounter, capturing the course of disease. At its core, an ontogenetic parcellation of the brain provides a reference frame for granular topographic anatomy, anatomical staging of neuroepithelial tumours and therapeutic profiling of intra-axial tumours. Meningiomas are assigned to the embryological territory of the meninges at their dural attachment, and pitNETs to the developmental sectors of the adenohypophysis. Data integrity is maintained by a standardised, continuously refined acquisition manual, structured data entry, manual curation, fortnightly case discussions and independent secondary assessment. With this protocol, we submit the framework, acquisition manual, codebook and data dictionary to peer review before expanding the registry to further centres. By embedding each tumour within the developmental architecture of the brain, the CTADb offers a transferable blueprint for an ontogenetic understanding of CNS tumours and provides an observational basis for evaluating ontogenetically tailored treatment concepts.

**Abbreviated summary:** Padevit et al. present the protocol of a registry that maps each central nervous system tumour onto the developmental architecture of the brain. Established at one centre, it is designed as the framework for a multicentre international database.

## Introduction

A comprehensive understanding of CNS tumourigenesis, progression and recurrence requires integrated, multidimensional and longitudinal data. Within such data, tumour anatomy is of particular interest, as growing evidence indicates that CNS tumours are not randomly distributed but follow distinct anatomical growth patterns that reflect the ontogenetic organisation of the brain and carry prognostic and potentially therapeutic implications.^1–7^ Resolving these patterns requires fine anatomical granularity, an ontogenetic reference frame and a longitudinal data structure, integrated with clinical, histomolecular and therapeutic information. Combining these elements within a single database may therefore deepen our understanding of how CNS tumours arise, progress and recur.

The major databases in neuro-oncology each achieve remarkable depth along specific dimensions. Population-based registries such as the Central Brain Tumor Registry of the United States (CBTRUS), which draws on data from the National Program of Cancer Registries and the Surveillance, Epidemiology and End Results (SEER) Program, provide comprehensive epidemiological insight, but capture tumour anatomy only at the level of broad topographic categories.^8,9^ The Cancer Genome Atlas (TCGA) offers unparalleled molecular resolution, while anatomical information remains rudimentary.^10^ The Glioma Longitudinal Analysis (GLASS) consortium adds the temporal dimension by profiling paired primary and recurrent gliomas, but traces their molecular rather than their anatomical evolution.^11^ Imaging resources such as the Brain Tumor Segmentation (BraTS) benchmark,^12^ in turn, provide expert segmentations of tumour subregions, mostly at a single time point, but without anatomical labels or ontogenetic embedding and with limited clinical and histomolecular information, such as survival and O^6^-methylguanine DNA methyltransferase (*MGMT*) promoter methylation status.^13,14^ Longitudinal imaging collections such as LUMIERE capture tumour evolution over time, but likewise provide no anatomical labels or ontogenetic annotation.^15^ Voxel-wise mapping studies have related tumour location to molecular alterations and outcome, but describe location in a standardised coordinate space rather than in relation to the developmental architecture of the brain.^4,16^ To our knowledge, no existing database combines granular anatomical phenotyping within an ontogenetic framework and longitudinal follow-up with comprehensive clinical and histomolecular data. Closing this gap requires a standardised framework that applies consistently across tumour entities, centres and the course of disease.

To this end, we developed the CNS Tumour Anatomy Database (CTADb), a longitudinal Research Electronic Data Capture (REDCap) registry that captures each included CNS tumour within the ontogenetic architecture of the brain. Its parameters are adapted to each tumour type, whereas its core principle, documenting each tumour in relation to its developmental origin, applies to all. The CTADb is designed to identify spatiotemporal tumour phenotypes and relate them to clinical outcome, to validate and extend anatomical staging, and to inform ontogenetically tailored treatment concepts. Here, we report its conceptual framework and methodology, describe its instruments, longitudinal structure and quality assessment procedures, and provide the complete acquisition manual (Supplementary File 1), codebook (Supplementary File 2) and data dictionary (Supplementary File 3). The CTADb was established at a single centre as the blueprint for a multicentre international registry, and with this protocol we submit its framework to peer review before expanding it to further centres.

## Materials and methods

### Study design

The CTADb is an observational, ambispective cohort registry with longitudinal follow-up, established at the Clinical Neuroscience Centre of the University Hospital Zurich, a tertiary referral centre for neuro-oncology in Switzerland, as the framework for a multicentre international database. Source data are drawn from the institutional electronic patient record, which has been in use since January 2012. Patients diagnosed between January 2012 and 31 December 2025 are captured retrospectively, whereas patients diagnosed from 1 January 2026 onward are enrolled prospectively.

Data are collected and managed using REDCap electronic data capture tools hosted at the University Hospital Zurich.^17,18^ REDCap is a secure, web-based software platform designed to support data capture for research studies, providing (i) an intuitive interface for validated data capture; (ii) audit trails for tracking data manipulation and export procedures; (iii) automated export procedures for seamless data downloads to common statistical packages; and (iv) procedures for data integration and interoperability with external sources. The CTADb comprises five entity-specific REDCap projects, for neuroepithelial tumours, metastases, primary CNS lymphomas, meningiomas and pituitary neuroendocrine tumours (pitNETs), which share a common core of instruments and are complemented by entity-specific variables; further entities can be added as additional projects. Partner centres will use the same instruments, acquisition manual, codebook and data dictionary, enter data in separate REDCap data access groups and, before contributing data, stage a common reference set of cases, so that inter-rater agreement can be quantified across centres.

### Objectives and outcome measures

The CTADb pursues three objectives: to assess the association between anatomical stage and overall survival in patients with newly diagnosed and recurrent neuroepithelial tumours, both retrospectively and prospectively; to characterise the pre– and post-treatment topography and morphology of cranial and spinal neuroepithelial tumours, metastases, primary CNS lymphomas, meningiomas and pitNETs at first diagnosis and at recurrence; and to relate their spatiotemporal behaviour to brain ontogeny, patient demographics, medical history, clinical presentation, histopathology and survival.

Outcome measures comprise overall, progression-free, recurrence-free and post-progression survival; the anatomical site and stage of recurrence or progression; and tumour volume, residual tumour volume and the anatomical site of residual tumour; and for pitNETs specifically, biochemical remission.^19^ Treatment-related measures comprise the extent of resection, the field of irradiation and the regimen of pharmacotherapy, with resection and irradiation assessed in relation to the ontogenetic framework of the tumour. First diagnosis is defined as the date of the first imaging study demonstrating the tumour. Overall survival is measured from first diagnosis to death from any cause. In patients with complete resection, recurrence-free survival is measured from first diagnosis to first recurrence or death; in patients with residual or unresected tumour, progression-free survival is measured from first diagnosis to first progression or death. Post-progression survival is measured from the MRI documenting first recurrence or progression to death from any cause. Progression and recurrence are determined according to entity-specific criteria, namely those of the Response Assessment in Neuro-Oncology (RANO) working group for brain metastases (RANO-BM)^20^ and meningiomas,^21^ the criteria of the International Primary CNS Lymphoma Collaborative Group (IPCG) for primary CNS lymphoma^22^ and RANO 2.0 for neuroepithelial tumours.^23^ In pitNETs, radiological response is recorded descriptively and complemented by the biochemical severity grade.

### Database workflow

The registry follows a cyclical workflow that links the database setup, case inclusion, data collection and quality assessment through iterative refinement (Fig. 1A). All data are acquired according to a standardised manual (Supplementary File 1), which guides data collection with a particular focus on the ontogenetic framework, topographic anatomy and anatomical staging.

**Figure 1.**
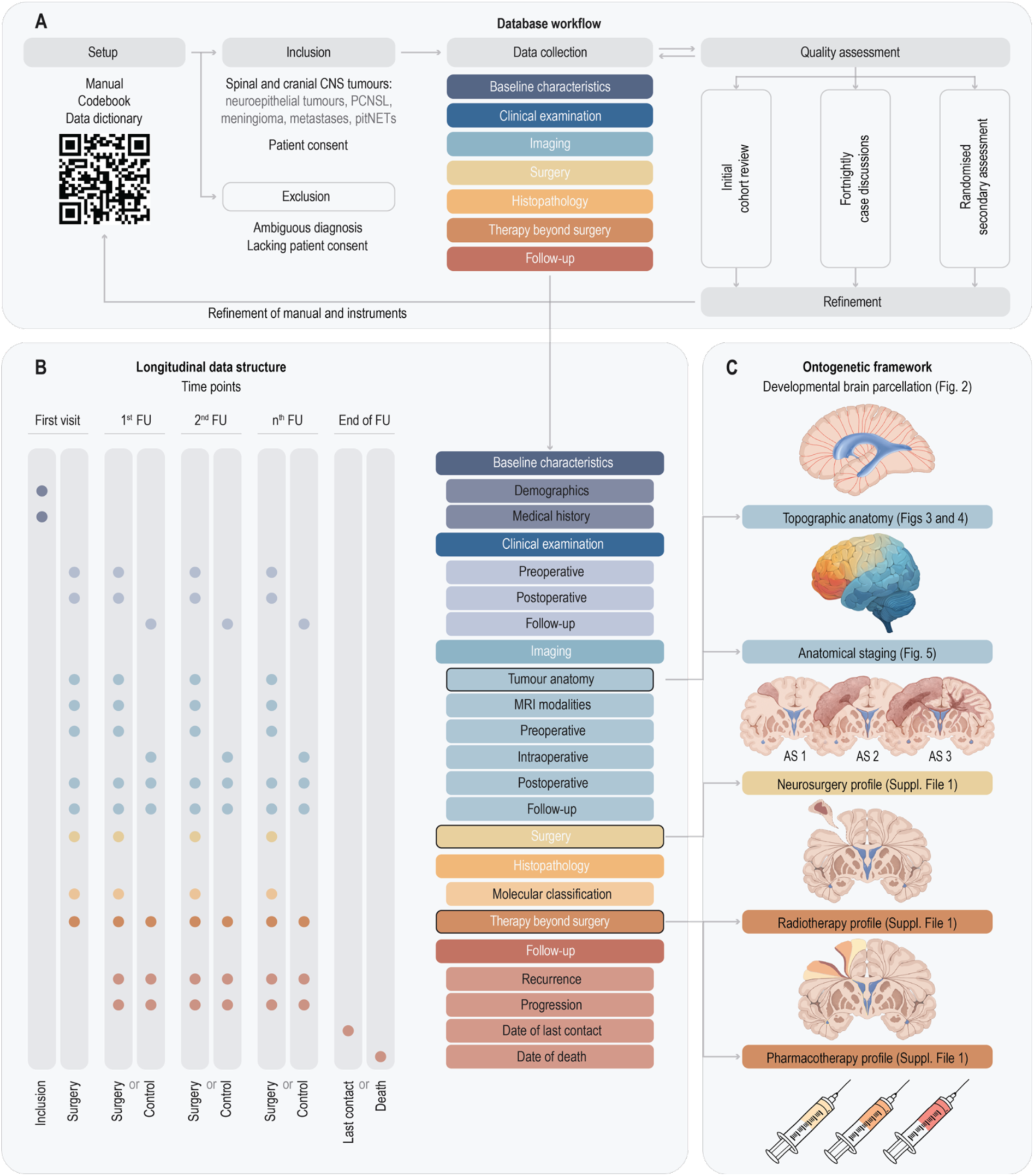
Architecture of the CTADb. The CTADb documents each included CNS tumour longitudinally and in relation to the ontogenetic architecture of the brain. **(A)** Database workflow. Data acquisition follows a standardised manual (QR code linking to the versioned repository). Patients with histopathologically confirmed CNS tumours who meet the consent requirements are included, and data are collected across seven dimensions. Three levels of quality assessment, differing in frequency and scope, can each trigger refinement of the manual and the instruments (arrows). **(B)** Longitudinal data structure. Fixed instruments are completed once at inclusion, whereas repeating instruments are re-documented at every subsequent encounter (dots), turning the disease course into a continuous trajectory rather than a single snapshot. Representative cases are shown in Supplementary File 4. **(C)** Ontogenetic framework. The ontogenetic parcellation of the brain serves as the reference against which topographic anatomy (Figs 3 and 4), anatomical stage (Fig. 5) and therapeutic profiles (Supplementary File 1) are interpreted. AS, anatomical stage; CTADb, CNS Tumour Anatomy Database; FU, follow-up; PCNSL, primary CNS lymphoma; pitNET, pituitary neuroendocrine tumour; Suppl. File, Supplementary File. Alt text: Three-part schematic of the registry. A shows the workflow from database setup and inclusion through data collection in seven dimensions to three levels of quality assessment that feed back into refinement. B is a grid of encounters against instruments, with dots marking which instruments are completed at each visit. C links the ontogenetic parcellation to topographic anatomy, anatomical stage, surgery, radiotherapy and pharmacotherapy.

Eligible patients present with a cranial or spinal neuroepithelial tumour, meningioma, metastasis, primary CNS lymphoma or pitNET, undergo resection or biopsy and have a histopathologically confirmed diagnosis and preoperative MRI. They must have signed the institutional general consent, introduced in January 2016, or, if treated before its introduction, fulfil the criteria for further use of health-related data without consent under Article 34 of the Swiss Human Research Act. No age limit is applied. Patients with an ambiguous or histopathologically unconfirmed diagnosis and patients with a documented refusal or withdrawal of consent are excluded. Case ascertainment relies on consecutive screening of the institutional surgical schedule, which functions as a prospectively maintained surgical database. Each potential case is verified against the clinical record, and the diagnosis is confirmed by the corresponding histopathological report before entry.

For each included patient, data are collected across seven dimensions: baseline characteristics, clinical examination, imaging, surgery, histopathology, therapy beyond surgery and follow-up. Within REDCap, entry errors are minimised by predefined value ranges, format constraints, controlled vocabularies, conditional branching logic, mandatory core fields and automatically calculated variables, such as age at diagnosis and survival intervals.

Beyond these automated checks, data quality is assessed at three complementary levels that differ in frequency, scope and the depth of refinement they can trigger (Fig. 1A). First, an initial cohort review was performed after the first 200 patients had been entered. As the most comprehensive assessment, it resolved inconsistencies in variable definitions and instrument logic and resulted in the current version of the manual and the REDCap instruments presented here. Second, all records are manually curated against the clinical and histopathological documentation and reviewed in fortnightly case discussions, in which ambiguous anatomical, ontogenetic and staging assignments are resolved by consensus. Third, a randomly selected subset of cases is independently reassessed on a regular basis by secondary assessors blinded to the initial assignment, testing the reproducibility of assignments across raters; disagreement that persists after discussion is adjudicated by a third reviewer not involved in either assessment.

Each level can trigger a refinement of the manual and the instruments whenever a discrepancy reveals an ambiguity in variable definitions. While the initial cohort review shaped the overall structure of the database, case discussions and secondary assessments continuously sharpen individual definitions; the CTADb is thus refined incrementally through its own application. Whenever a refinement substantially alters the definition or structure of a variable, this variable is re-assessed in all previously entered records, so that the entire cohort is documented consistently. All refinements are versioned in the manual, codebook and data dictionary, allowing every analysis to be traced to the definitions in force at data extraction.

### Longitudinal data structure

The registry captures each patient’s disease course from inclusion and index surgery through every subsequent surgery or clinical and radiological control to death or last documented contact (Fig. 1B). Demographics and medical history are recorded once at inclusion, and the date of death or last documented contact at the end of observation; all other instruments are completed at each corresponding encounter. Changes in clinical status, tumour anatomy and histomolecular profile are thereby captured as a continuous trajectory. Representative cases are shown in Supplementary File 4.

### Variables and data sources

Each variable is defined in the codebook (Supplementary File 2), while its source and embedding in REDCap are captured in the data dictionary (Supplementary File 3). All variables are derived from routine clinical care; no examinations are added for the purpose of the registry. Clinical variables comprise standardised neurological and functional assessments, including the Karnofsky performance status^24^ and the modified Rankin Scale,^25,26^ abstracted from the clinical record. Radiological data include MRI and, where available, *O*-(2-[^18^F]fluoroethyl)-L-tyrosine (FET) PET and blood oxygen level-dependent (BOLD) imaging of cerebrovascular reactivity, retrieved from the institutional picture archiving and communication system. The availability of FET PET and BOLD imaging is documented for each examination, and, where present, they are incorporated into the anatomical assessment. All MRI examinations are exported in Digital Imaging and Communications in Medicine (DICOM) format, pseudonymised and stored securely and separately from REDCap on institutional neurosurgical research servers.

Histomolecular variables record the diagnosis according to the WHO classification valid at the time of treatment, together with type-specific histological and molecular markers. Where the recorded markers permit, diagnoses made under earlier editions can be mapped at analysis to the fifth edition of the WHO classification of CNS tumours (2021),^27^ yielding a harmonised integrated diagnosis. Therapeutic profiles document every treatment applied over the disease course, including neurosurgery, radiotherapy and pharmacotherapy, with their type, sequence and regimen. As for the histomolecular variables, therapeutic parameters are adapted to each tumour entity, so that entity-specific treatments are captured in a structured manner. The extent of resection and the field of irradiation are additionally interpreted ontogenetically, as detailed below.

### Ontogenetic framework

At the core of the database lies an ontogenetic framework, approximated by an ontogenetic parcellation of the brain (i), in relation to which the granular topographic anatomy (ii), the anatomical stage (iii), currently defined for neuroepithelial tumours,^5–7,28^ and the therapeutic profile (iv) of intra-axial tumours are interpreted (Fig. 1C).

#### (i) Ontogenetic parcellation (Fig. 2)

The developmental organisation of the brain provides the reference frame of the database and is approximated by an ontogenetic parcellation of the brain into radial units. This approach builds on the concept that the macro– and microanatomy of the mature brain reflect its morpho– and histogenetic history (Fig. 2A). At the macroscopic level, the developmental territories of the neural tube become progressively folded, displaced and nested through fissuration, sulcation and gyration as it develops into the mature brain. At the cellular level, radial glia span the neuroepithelium from the ventricular to the pial surface and serve as scaffolds for their migrating progeny, thereby partitioning the neural tube into radially organised ontogenetic units, which in the mature brain connect a cortical segment with its ventricular segment.^6^ On MRI, the borders of ontogenetic units are approximated by ventriculopetal extrapolation of sulcal trajectories towards the closest ventricular segment (Fig. 2B). Intra-axial tumours may respect these borders, displace them or infiltrate adjacent units, as illustrated in representative cases (Fig. 2C).

**Figure 2.**
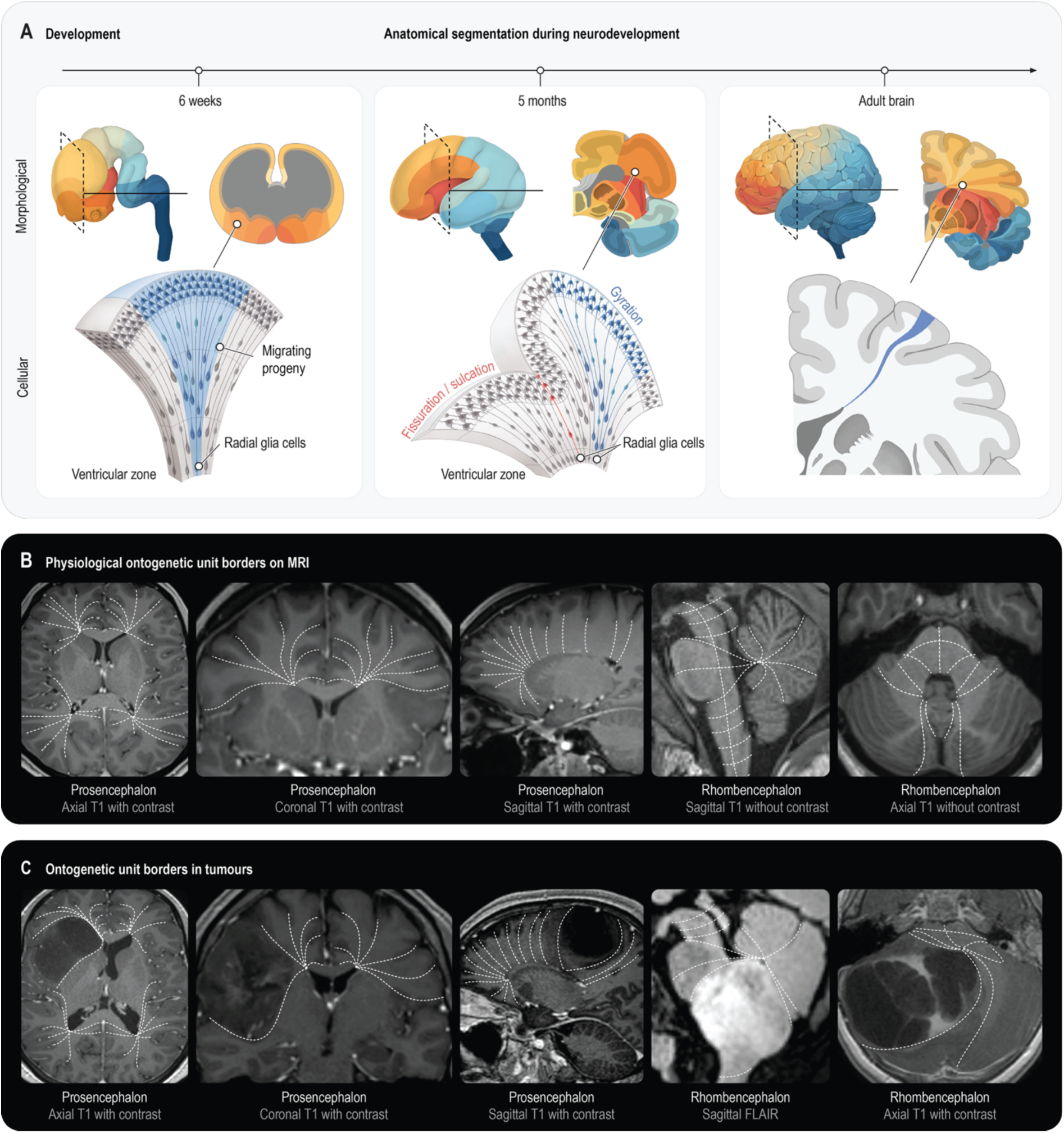
Ontogenetic parcellation. Arising from the radial organisation of the developing brain, ontogenetic units constitute a reference frame that can be delineated in both the healthy and the tumour-bearing brain. **(A)** Development. From the neural tube to the mature brain, developmental territories (colours) become progressively folded, displaced and nested (top), resulting in a hierarchy of ontogenetic units of increasing order. At the cellular level (bottom), radial glial cells span the neuroepithelium from the ventricular zone to the pial surface and guide their migrating progeny, establishing radially organised ontogenetic units. Fissuration and sulcation (red) and gyration (blue) progressively deform these units, which in the mature brain connect a cortical segment with its ventricular segment. **(B)** Physiological ontogenetic units on MRI. In the absence of a tumour, unit borders are approximated by ventriculopetal extrapolation of sulcal trajectories (dashed lines). **(C)** Ontogenetic units in tumours. Tumours may respect, displace or infiltrate physiological unit borders. Alt text: Drawings and MRI scans explaining ontogenetic units. A shows, from the neural tube to the mature brain, colour-coded developmental territories that become folded and nested, above radial glial cells spanning the developing cortical wall and the deformation of these radial units by sulcation and gyration. B shows MRI of a healthy brain with dashed lines extending sulcal trajectories towards the ventricle, and C shows tumours whose unit borders are respected, displaced or infiltrated.

#### (ii) Topographic anatomy (Figs 3 and 4)

Assigning a tumour to its ontogenetic units requires a precise description of its location and extension. Intra-axial tumours are therefore documented according to a hierarchical anatomical parcellation of 96 encephalic units.^29^ Nomenclature follows the *Terminologia Anatomica* and *Terminologia Neuroanatomica*,^30^ with the central and limbic lobes considered separate lobes, following Yaşargil.^31^ The parcellation comprises five anatomical domains. The first domain contains the cerebral lobes, namely the frontal, central, parietal, occipital, temporal, insular and limbic lobes. The second consists of the cerebral gyral segments, each defined as the sum of its cortex and the underlying white matter, since neoplastic lesions typically involve entire gyral segments rather than the cortex alone. The third encompasses the central prosencephalic structures, namely the caudate nucleus, putamen, globus pallidus, claustrum, internal capsule, thalamus, hypothalamus, hippocampus, amygdala and corpus callosum. The fourth comprises the brainstem, subdivided into mesencephalon, pons and medulla oblongata, and the cerebellum, subdivided into the cerebellar peduncles, lobes, and vermian and hemispheric lobules. The fifth covers the ventricular system, subdivided into the frontal horn, body, atrium, occipital horn and temporal horn of the lateral ventricles, the third ventricle, and the apex, lateral recess, obex and fastigium of the fourth ventricle. Supratentorial structures are illustrated in Fig. 3A–E. To increase spatial resolution, the major frontal, temporal and cingulate gyri are further divided into anterior, middle and posterior segments, and the inferior frontal gyrus into its orbital, triangular and opercular parts (Fig. 3A, C). The cerebral white matter is additionally stratified by depth into subcortical, subgyral, gyral and lobar white matter sectors, so that the radial depth of tumour extension can be recorded (Fig. 3E). Infratentorial structures are illustrated in Fig. 4A–E, with an analogous stratification of the cerebellar white matter into subcortical, sublobular, lobular and lobar sectors (Fig. 4E). As tumour involvement is recorded at the finest level of each anatomical domain, data can be aggregated to any higher level of the hierarchy, for instance from gyral segments to gyri and lobes or from cerebellar lobules to lobes, and converted into conventional classifications, ensuring comparability with other studies.

**Figure 3.**
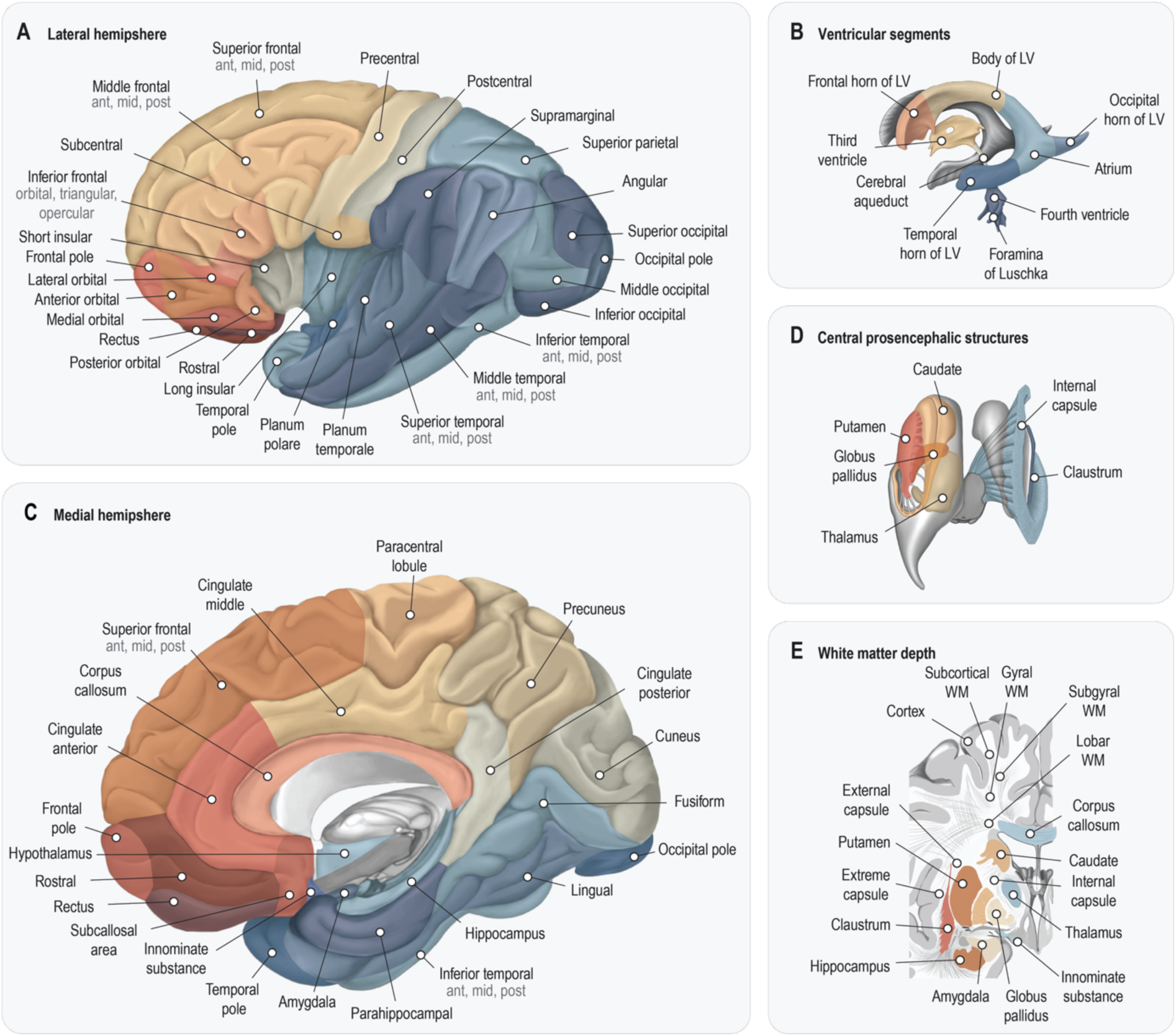
Topographic anatomy of supratentorial structures. Anatomical parcellation, comprising the gyral segments of the lateral (**A**) and medial (**C**) hemisphere, the ventricular segments (**B**), the central prosencephalic structures (**D**) and the depth stratification of the white matter (**E**). ant, anterior; LV, lateral ventricle; mid, middle; post, posterior; WM, white matter. Alt text: Colour-coded drawings of the lateral and medial cerebral hemisphere with labelled gyral segments, the ventricular system, the deep grey nuclei with the internal capsule, and a coronal section showing the white matter depth layers.

**Figure 4.**
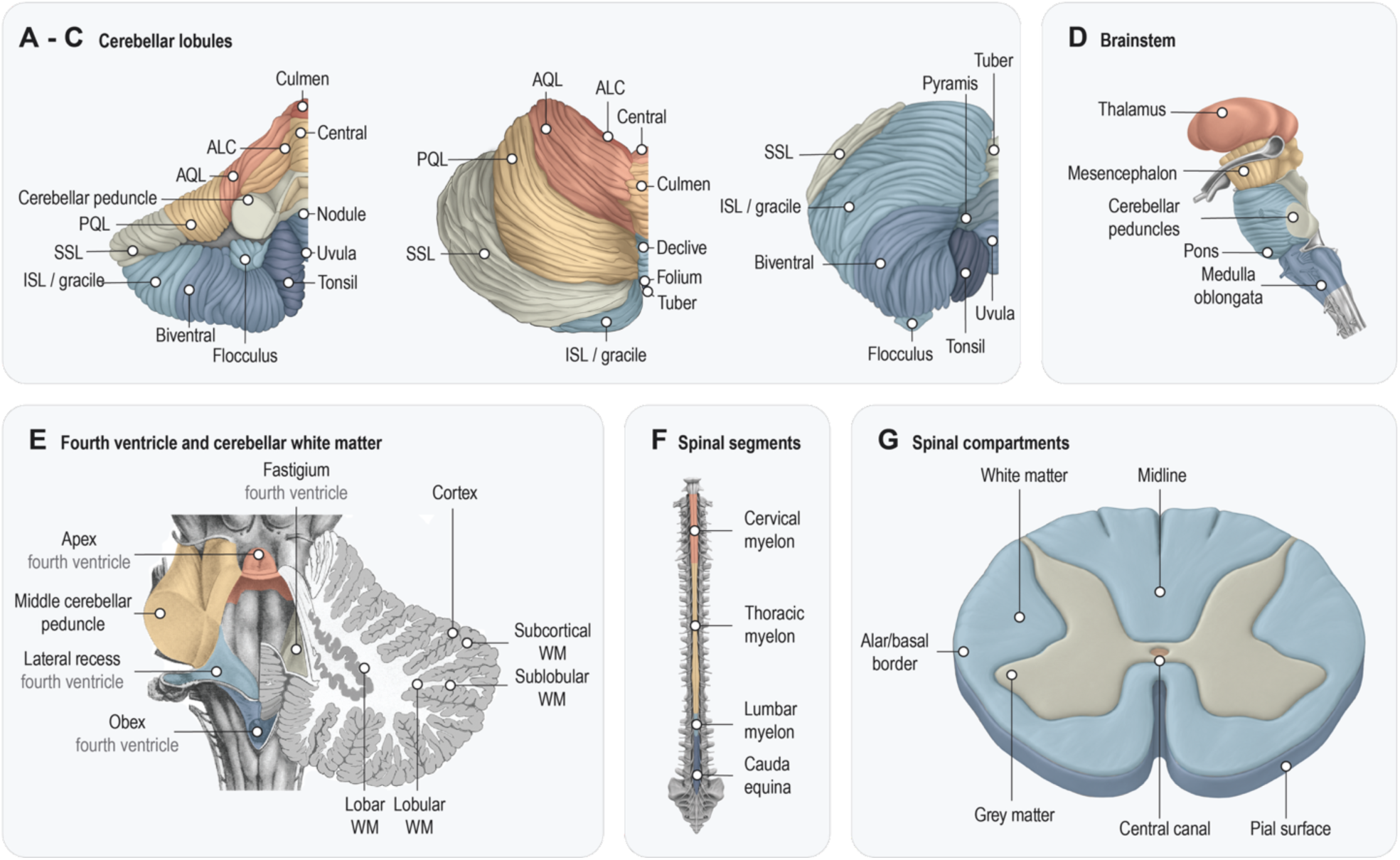
Topographic anatomy of infratentorial and spinal structures. Anatomical parcellation, analogous to Fig. 3, comprising the cerebellar lobules (**A**–**C**), the brainstem (**D**), the fourth ventricle and cerebellar white matter (**E**), the spinal segments (**F**) and the spinal compartments with the axial developmental domains of the spinal cord (**G**). ALC, ala lobuli centralis; AQL, anterior quadrangular lobule; ISL, inferior semilunar lobule; PQL, posterior quadrangular lobule; SSL, superior semilunar lobule; WM, white matter. Alt text: Colour-coded drawings of the cerebellum in three views with labelled lobules, the brainstem, the fourth ventricle with the layers of cerebellar white matter, the spinal cord segments and the spinal compartments with the axial domains of the cord.

Spinal tumours are documented by segment, namely cervical, thoracic and lumbar spinal cord and cauda equina (Fig. 4F), and by compartment, namely intramedullary, intradural extramedullary or extradural. Within each segment, intramedullary tumours are further assigned on axial MRI to the developmental domains of the spinal cord, which, like the brain, is organised radially around its ventricular lumen. Radially, involvement is recorded from the central canal, derived from the ventricular zone, through the grey matter of the mantle layer to the white matter of the marginal layer and beyond the pial surface; dorsoventrally, alar and basal plate derivatives are separated by a transverse line through the central canal that approximates the embryonic sulcus limitans; and laterally, tumours are classified as left, right or crossing the midline (Fig. 4G).

Extra-axial tumours are documented according to the anatomical definitions of Al-Mefty’s *Meningiomas*.^32^ Where available, preoperative digital subtraction angiography is additionally reviewed to identify the arterial supply of the tumour at the level of individual feeding arteries. As these tumours arise outside the brain parenchyma, they are not mapped onto the ontogenetic parcellation; instead, they are interpreted ontogenetically through the embryological origin of the meninges at their dural attachment. The cranial meninges form a mosaic of developmental territories: neural crest-derived meninges cover the anterior convexity, falx, lateral skull base and tentorium, paraxial mesoderm-derived meninges the anterior and central skull base and the posterior convexity, and dorsal mesoderm-derived meninges the dorsal posterior fossa. These territories differ in the prevalence of genetically distinct meningioma subgroups, with *NF2*-associated tumours prevailing in neural crest-derived and *AKT1*-, *KLF4*-, *SMO*– or *POLR2A*-mutant tumours in paraxial mesoderm-derived meninges.^33,34^

In contrast to meningiomas, pitNETs derive from an epithelial organ, the adenohypophysis, whose developmental cytoarchitecture provides their ontogenetic reference frame.^19^ The adenohypophysis derives from Rathke’s pouch, an invagination of the oral ectoderm, whose progenitors are committed to their hormonal lineages by distinct transcription factors: TPIT for corticotroph cells, PIT-1 for somatotroph, lactotroph and thyrotroph cells, and SF-1 for gonadotroph cells.^35–37^ In the mature gland, these lineages are spatially organised, with corticotroph cells concentrated in a central wedge and somatotroph and thyrotroph cells in the two lateral wings. The same transcription factors define the lineages of pitNETs,^38^ and tumours of each lineage arise preferentially within the sector of their cell of origin, corticotroph tumours centrally and PIT-1-lineage tumours laterally.^19^ Accordingly, displacement and invasion are recorded separately for the central wedge and each lateral wing. Extrasellar extension is documented by medial cavernous sinus invasion and the percentage of internal carotid artery encasement on each side, together with suprasellar, sphenoid and clival extension; cavernous sinus invasion is additionally graded according to Knosp, the established reference standard.^39^ From these variables, an entity-specific anatomical stage (0–IV) is assigned, and the extent of resection is documented on the same coronal compartments, from the medial cavernous sinus walls through the lateral thirds to the central wedge.^19^ Endocrine activity is recorded as normalised laboratory values, together with the phenotype-specific severity score before and after each intervention.

For both intra– and extra-axial tumours, anatomical assignments are based on preoperative MRI, with all available sequences, including T1-weighted imaging with and without contrast, T2-weighted imaging, fluid-attenuated inversion recovery and diffusion-weighted imaging, evaluated jointly across all acquired planes rather than on a single sequence or slice. Assignments are complemented by the intraoperative findings documented in the operative report and repeated on each follow-up examination to capture the spatiotemporal evolution of the tumour. Tumour and residual tumour volumes are additionally determined on preoperative, postoperative and follow-up MRI, separately for the contrast-enhancing and the non-enhancing T2/FLAIR-hyperintense component of intra-axial tumours and for the contrast-enhancing tumour of extra-axial tumours. Volumes are measured by segmentation using 3D Slicer or, where segmentation is not feasible, approximated by the ellipsoid formula.^40^ The method of measurement is recorded for each volume, and the separate residual volumes allow the extent of resection of gliomas to be classified according to the RANO resect criteria.^41^

#### (iii) Anatomical stage (Fig. 5)

Since the anatomical progression of neuroepithelial tumours mirrors brain ontogeny in reverse, their spatial pattern can be translated into an anatomical staging system. Anatomical stage 1 comprises tumours without subventricular spread or mesenchymal CNS pattern; anatomical stage 2 comprises tumours with segmentally confined or diffuse subventricular spread; and anatomical stage 3 comprises tumours with mesenchymal CNS patterns or systemic metastases (Fig. 5A). Staging follows an inverse hierarchical workflow (Fig. 5B). Tumours are first assessed for mesenchymal CNS patterns, namely perivascular invasion, leptomeningeal infiltration, CSF spread, internal capsule invasion or callosal infiltration, and for systemic metastases, either of which defines anatomical stage 3. In their absence, segmentally confined or diffuse subventricular spread defines anatomical stage 2. All remaining tumours are assigned stage 1 and further subclassified by their extent relative to the gyral ontogenetic unit into subradial confinement (in situ or subgyral) and radial confinement (gyral or supragyral). Anatomical staging is based exclusively on imaging and does not incorporate histopathological, molecular or clinical information. It is assigned on the last MRI before index surgery and reassessed on all subsequent MRI.

**Figure 5.**
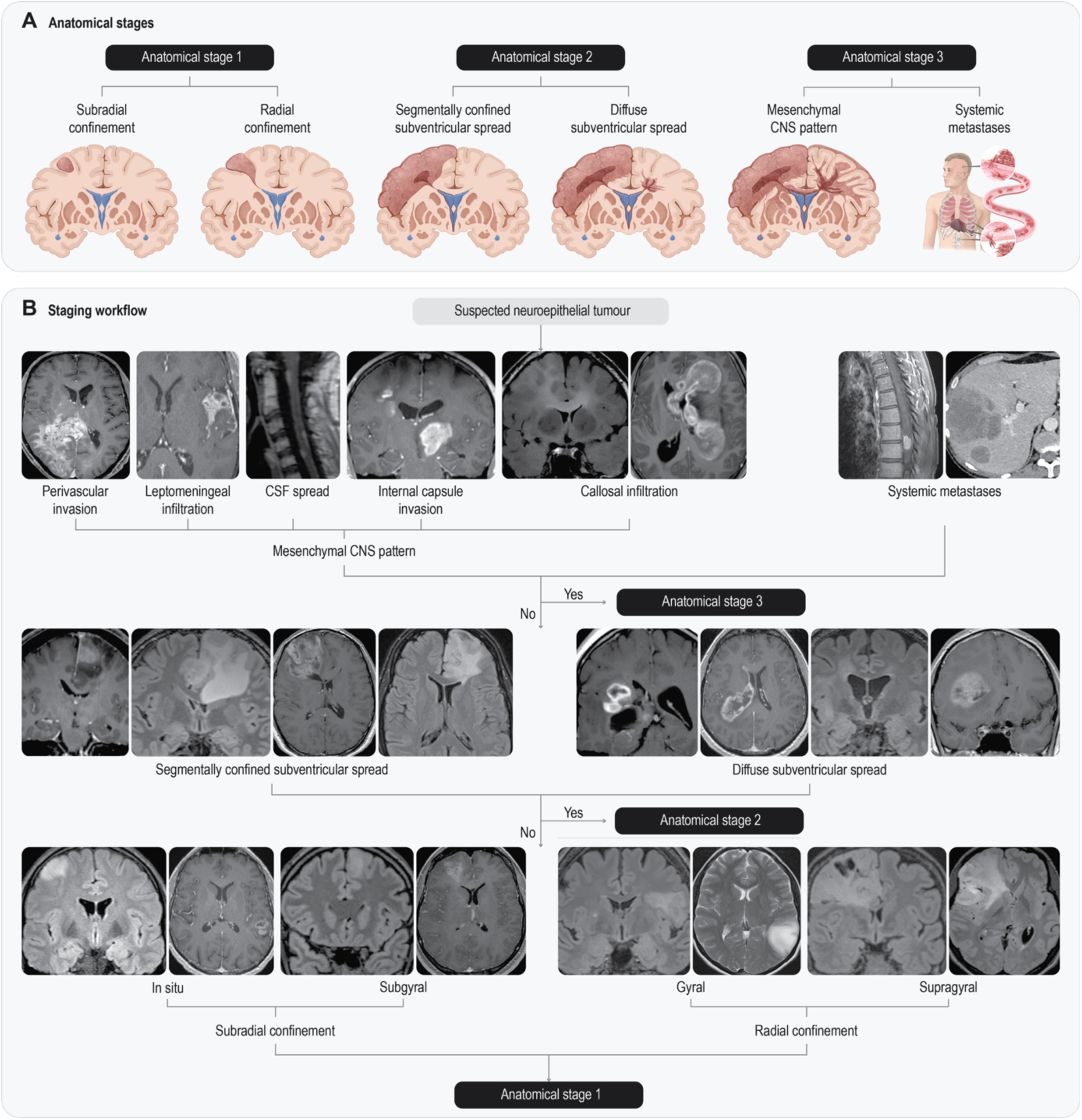
Anatomical staging. In their anatomical progression, neuroepithelial tumours inversely recapitulate brain ontogeny, a sequence that is captured by anatomical staging. (**A**) Anatomical stages. Tumours without subventricular spread or mesenchymal CNS pattern correspond to AS 1, tumours with subventricular spread to AS 2, and tumours with mesenchymal CNS patterns or systemic metastases to AS 3. (**B**) Staging workflow. Assessment proceeds from the highest stage downwards, so that the most advanced anatomical feature determines the stage; AS 1 tumours are further subclassified by their radial extent into subradial (in situ, subgyral) and radial (gyral, supragyral) confinement. Representative MRI and CT examples illustrate each decision step. AS, anatomical stage. Alt text: Coronal brain drawings and a body schematic illustrate subradial and radial confinement (stage 1), subventricular spread (stage 2), and mesenchymal CNS patterns or systemic metastases (stage 3). Below, a flowchart with MRI and CT examples tests first for stage 3 features, then for subventricular spread, and assigns all remaining tumours to stage 1, subclassified as subradial (in situ, subgyral) or radial (gyral, supragyral) confinement.

#### (iv) Therapeutic profiling

The therapeutic profile comprises all treatment modalities applied over the disease course, including the extent of resection, the field of irradiation and the administered pharmacotherapeutic agents. Beyond these conventional parameters, each treatment is interpreted in relation to the ontogenetic parcellation (i), the topographic anatomy (ii) and the anatomical stage (iii), so that the extent of surgery and irradiation can be assessed against the ontogenetic architecture of the tumour. To this end, intra-axial tumour components are assigned to five ontogenetic compartments along the ventriculocortical axis, namely cortical/subcortical, gyral, periventricular, subventricular and mesenchymal, the latter further specified by its route of spread (along white matter tracts, leptomeningeal or perivascular, through the CSF or haematogenous). These compartments are recorded for residual tumour, for metabolically active or hypoxic areas within and beyond the conventional tumour bulk on FET PET or BOLD imaging, for the planning target volume of radiotherapy and for each recurrence or progression. Independently of its extent, a resection is considered ontogenetically tailored when it follows the borders of the involved ontogenetic units rather than the margin of the tumour bulk, extending laterally from sulcus to sulcus, while its depth is determined by tumour extension and surgical judgement. Each recurrence or progression is further localised by its contact with the resection cavity and by whether it arises within or outside the ontogenetic unit of the treated tumour, so that failure patterns can be read against the preceding treatment. Operational definitions are provided in the acquisition manual (Supplementary File 1).

### Bias and missing data

Three sources of bias are inherent to the design. First, the restriction to histopathologically confirmed tumours and to patients with consent introduces selection bias, as lesions managed exclusively conservatively and patients without consent are not captured. Second, the retrospective component is subject to information bias, as data quality depends on routine documentation. Third, revisions of the WHO classification since 2012 may cause diagnostic misclassification; diagnoses are therefore recorded according to the classification valid at the time of treatment and harmonised as described above.

Missing values are coded as not available. Time-dependent clinical assessments that cannot be reliably reconstructed, such as the Karnofsky performance status and the modified Rankin Scale, are not estimated retrospectively, and no values are imputed at data entry. Since data originate from routine care, patients without further visits cannot be reliably classified as lost to follow-up and are censored at their last documented contact in survival analyses.

### Statistical analysis

This protocol reports no outcome data or inferential analyses. All eligible consecutive cases are included without sampling, and no formal sample size calculation was performed; based on institutional case volumes, the CTADb is anticipated to comprise up to 10,000 patients over the planned observation period from 2012 – 2034. Continuous variables are recorded as raw values without categorisation. Analyses will be specified in separate protocols before data extraction and performed in R and Python, with retrospective and prospective data analysed both separately and combined.

### Ethics

The registry was approved by the Cantonal Ethics Committee Zurich (BASEC 2024-02016). All procedures were performed in accordance with the Declaration of Helsinki and its later amendments. Patients treated from January 2016 onward are included only if they signed the institutional general consent; for patients treated before its introduction, data are used under Article 34 of the Swiss Human Research Act, as approved by the ethics committee. The coded MRI images shown as case examples in the figures and supplementary files are derived either from a previously published cohort or from patients who signed the institutional general consent.

### Use of large language models

Claude (Anthropic; Opus 5.5) was used to revise the language, style and structure of the manuscript text written by the authors; it was not used to generate or analyse data. Claude and ChatGPT (OpenAI; GPT-6) were additionally used to assist in drafting figure layouts, which were subsequently revised and finalised in Illustrator by the authors. All authors reviewed the resulting content and take full responsibility for the manuscript.

## Discussion

The CTADb introduces an ontogenetic framework as the organising principle of a CNS tumour registry. Rather than documenting tumours as isolated lesions defined by their lobar location and contrast-enhancing burden, it records each tumour in relation to the neurodevelopmental architecture of the brain, thereby shifting tumour assessment from a tumour-centred to a developmental perspective.

Neuroepithelial tumours appear to re-enact brain development in a pathological form.^7^ At the cellular level, neoplastic transformation, aberrant cellular differentiation and dedifferentiation retrace physiological developmental trajectories, a process reflected in their molecular programmes and histoarchitecture.^7,42–47^ This logic is mirrored in the anatomical behaviour of these tumours,^5–7,28,48^ whose growth patterns follow the ontogenetic organisation of the brain. The underlying anatomical evidence, however, stems from retrospective cohorts assessed predominantly at first diagnosis, with staging restricted to neuroepithelial tumours.^5,28,48^ Whether ontogenetic principles hold across other tumour entities and over the entire disease course remains to be established, a question the CTADb is designed to address.

The potential of this framework spans three levels. Scientifically, the registry permits testing whether the ontogenetic principles established for neuroepithelial tumours extend to other entities, namely meningiomas of mesodermal and neural crest derivation, pitNETs derived from Rathke’s pouch, metastases and primary CNS lymphomas, and allows ontogenetic patterns of progression and recurrence to be characterised over the entire disease course. It further enables prospective validation of anatomical staging against progression-free and overall survival. Linking anatomical, molecular, therapeutic and outcome data in the same patients makes it possible to relate the ontogenetic site of origin and the pattern of progression to molecular subgroups and survival. Clinically, the CTADb provides the data required to advance recently proposed ontogenetically tailored treatment concepts, as it relates the spatial extent of treatment to tumour topography within its ontogenetic framework.^7^ Methodologically, the published acquisition manual, codebook and data dictionary allow other centres to adopt the framework, as foreseen for its multicentre international expansion. The anatomical and ontogenetic annotation of the CTADb may, in turn, complement existing epidemiological, molecular and imaging resources.

Realising this potential depends on the robustness of the underlying design. Anatomical phenotyping builds on a hierarchical parcellation derived from a topographic atlas of the human brain, refined by gyral segmentation and depth stratification of the white matter and recorded at its finest level, so that data can be aggregated to any coarser classification.^29^ Consecutive case ascertainment limits selection bias within the surgical population, histopathological confirmation of every case reduces diagnostic uncertainty, and the repeated assessment of all time-varying variables at each encounter enables spatiotemporal analyses that cross-sectional designs cannot support. Finally, multilevel quality assessment, iterative refinement of the instruments and retrospective re-assessment after major revisions safeguard the consistency of anatomical and ontogenetic assignments across the entire cohort.

Beyond the sources of bias outlined in the Materials and methods, the main limitation of the CTADb is the expert-dependent nature of ontogenetic assignment. Radial ontogenetic units cannot be visualised directly and are approximated on MRI. While inter-rater agreement has been reported for anatomical staging of H3 G34-mutant diffuse hemispheric gliomas, it has yet to be established for the granular parcellation and ontogenetic assignments across entities.^28^ Although expert-based manual curation provides high anatomical precision, it is labour-intensive and may limit expansion to larger cohorts and additional centres. Finally, anatomical staging has so far been validated only for diffuse gliomas,^5,28^ whereas the staging system for secretory pitNETs has only recently been proposed.^19^ Moreover, ontogenetically tailored treatment concepts have not yet been evaluated in clinical practice, a gap the CTADb is designed to address.

In conclusion, the CTADb may be the first registry to embed CNS tumours within the ontogenetic architecture of the brain, combining granular anatomical phenotyping, anatomical staging and therapeutic profiling with longitudinal follow-up in a single, quality-controlled framework. As a transferable blueprint, it lays the foundation for an ontogenetically grounded understanding of CNS tumours and provides an observational basis for evaluating ontogenetically tailored treatment concepts.

## Data availability

This protocol describes the design of the CTADb; no patient-level data are reported or analysed. The acquisition manual, codebook and data dictionary are provided as Supplementary Files 1–3 (version 1.0). These and all subsequent versions are deposited on Zenodo under a versioned digital object identifier (doi: 10.5281/zenodo.23578804). Patient-level data will be available from the corresponding author upon reasonable request, subject to approval by the Cantonal Ethics Committee Zurich.

## Supplementary material

Supplementary material is available online with this preprint and at Zenodo (doi: 10.5281/zenodo.23578804).

## Supporting information

Supplementary_file1_manual

Supplementary_file2_codebook

Supplementary_file3_dictionary

Supplementary_file4_caseexamples

