## Supplementary_file1_manual for "Tumours in their developmental context: the Central Nervous System Tumour Anatomy Database"

### Tumours in their developmental context: the Central Nervous System Tumour Anatomy Database. Acquisition manual, version 1.0


Luis Padevit[1,2], MD, Cedric Payer[1,2], MMed, Kevin Zanon[1,2], MMed, Vinzent L. Lindemann[1,2], MMed, Krishna Ranjith Kadali[1,2], MD, Miles Burri[1,2], MD, Francesca Serra[1,2], MMed, Jeanne Weltert[1,2], MMed, Luca Zanuttini[3], MD, Giulia Senn[1,2], MMed, Daniel Chiang[1,2], MMed, Alexandros Liatsos[1,2], MD, Carlo Serra[1,2], MD, Niklaus Krayenbühl[1,2,4], MD, Benjamin Beyersdorf[1,2], MD, Emanuel Wicki[2,5], MSc ETH, Michael Weller[6], MD, Luca Regli[1,2], MD, Kevin Akeret[*,1,2], MD, PhD

1 Department of Neurosurgery, Clinical Neuroscience Centre, University Hospital Zurich and University of Zurich, Zurich, Switzerland

2 *nous* Laboratory, University Hospital Zurich and University of Zurich, Zurich, Switzerland

3 Department of Biomedical and Neuromotor Sciences (DIBINEM), University of Bologna, Bologna, Italy

4 Division of Paediatric Neurosurgery, University Children's Hospital, Zurich, Switzerland

5 Computer Vision Laboratory, Department of Information Technology and Electrical Engineering, ETH Zurich, Zurich, Switzerland

6 Department of Neurology, Clinical Neuroscience Centre, University Hospital Zurich and University of Zurich, Zurich, Switzerland

**Corresponding author:**
*Kevin Akeret, MD, PhD
Department of Neurosurgery, nous laboratory (www.nouslab.ch)
Clinical Neuroscience Centre, University Hospital and University of Zurich
Rämistrasse 100
CH-8091 Zurich, Switzerland
**Email:** kevin.akeret@usz.ch

### Introduction

This manual is intended as a companion document to the Central Nervous System Tumour Anatomy Database (CTADb) and its implementation in REDCap. It serves as a practical guide to data entry, documenting the coding conventions and procedures adopted to ensure consistent and reproducible data acquisition across all database records. As the database continues to evolve, contributions and extensions of this document are encouraged. Any proposed amendments, however, should be rigorously validated against existing entries to safeguard data consistency and integrity. Furthermore, this manual is subject to version control; any substantive revision will be released as a new, separately versioned document. The present version is 1.0; all versions are released on Zenodo under a versioned digital object identifier (doi: 10.5281/zenodo.23578804).

### Scope

This manual operationalises the protocol of the CTADb for data entry; the conceptual framework, rationale and design are described in the accompanying protocol article. Variables are defined in the codebook (Supplementary File 2), and their implementation in REDCap is documented in the data dictionary (Supplementary File 3).

### Database structure

#### *Overview and set-up*

The architecture of the CTADb is summarised in Figure 1. Data entry follows the present manual, the codebook (Supplementary File 2) and the data dictionary (Supplementary File 3), all accessible via the QR code in Figure 1. Patients are subsequently screened for inclusion, data are collected across seven dimensions, and three levels of quality assessment feed back into the continuous refinement of the manual and the instruments.

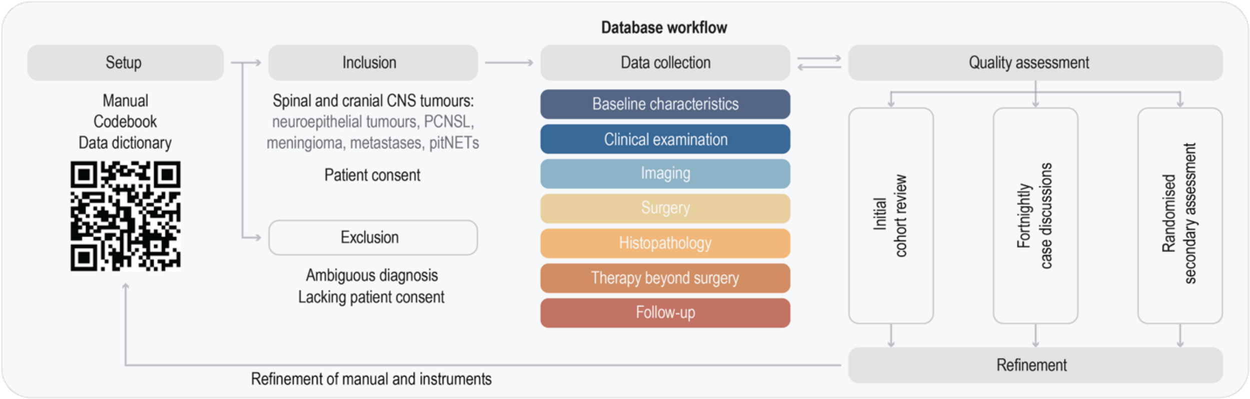


**Figure 1.** Architecture of the CTADb.

##### *Inclusion*

Data entry commences with the Screening & Enrolment section, which establishes and documents each patient's eligibility for inclusion in the CTADb. Patients with histopathologically confirmed spinal or cranial CNS tumours, namely neuroepithelial tumours, primary CNS lymphomas, meningiomas, metastases and pituitary neuroendocrine tumours (pitNETs), are eligible, whereas patients with an ambiguous diagnosis or refused consent are excluded (Figure 1). No age limit is applied. Within this section, the predefined inclusion and exclusion criteria are verified, together with any documented refusal or withdrawal of consent to the further use of personal health data and/or biological material. The General Consent status and its corresponding date are likewise recorded here, after which eligibility for inclusion in the CTADb is determined and documented.

##### *Data collection*

Following enrolment, data are entered into four further instruments, which follow the patient chronologically: Baseline, Surgical Visit, Control Visit and End of Study. Within these instruments, data are grouped into seven colour-coded dimensions, namely baseline characteristics, clinical examination, imaging, surgery, histopathology, therapy beyond surgery and follow-up, several of which are subdivided into further subcategories. Figure 2 indicates at which time points each dimension and subcategory is recorded.

At study entry, **Baseline data** are collected to characterise the patient. These comprise the date of first diagnosis, defined as the date of the first imaging study demonstrating the tumour; demographics, including year of birth, age at diagnosis, sex and handedness; and medical history, including established or potential risk factors such as cardiovascular and metabolic comorbidities, smoking status, previous exposure to ionising radiation and hereditary cancer syndromes. These data are recorded once, at the time of first diagnosis; subsequent changes are not captured.

Each relevant MRI time point is thereafter assigned to either a **Surgical Visit** or a **Control Visit**. Imaging acquired in association with a surgical intervention, including preoperative, intraoperative and postoperative MRI, is allocated to a Surgical Visit, whereas imaging obtained during longitudinal surveillance is assigned to a Control Visit. At each time point, imaging is systematically assessed, DICOM data are exported, tumour anatomy is characterised and anatomical staging is performed.

A **Surgical Visit** encompasses six dimensions. Clinical examination is documented preoperatively and postoperatively. Neurological symptoms are assessed systematically, with all symptoms, including their laterality, precoded in REDCap. Clinical scores including the Karnofsky performance status (KPS)[1] and modified Rankin scale (mRS)[2,3] are extracted from the patient record; where these are unavailable, no retrospective imputation is performed. Imaging comprises tumour anatomy, anatomical staging of neuroepithelial tumours and pitNETs, the imaging modalities acquired, such as FET-PET and/or BOLD, and the preoperative, intraoperative and postoperative scans. Where FET-PET and/or BOLD data are available, tumour anatomy is additionally assessed separately on these modalities. The surgery domain captures the operative details documented in the surgical report, including the use of intraoperative neuronavigation, neuromonitoring, ultrasound, 5-ALA and intraoperative MRI, as well as the time of the procedure. The procedure is classified as biopsy or resection. The extent of resection is classified as partial resection (residual tumour on postoperative MRI), gross total resection (no residual tumour) or supratotal resection (resection beyond the radiologically visible tumour). In meningiomas, the extent of resection is additionally graded according to Simpson.[4] In gliomas, the extent of resection is additionally classified at analysis according to the RANO resect criteria, which are derived from the separately recorded contrast-enhancing and non-enhancing residual tumour volumes on postoperative MRI.[5] In pitNETs, the resected compartments are documented on the coronal compartment model (see Tumour anatomy).

Independently of its extent, every resection of an intra-axial tumour is documented as ontogenetically tailored or not, according to the definition given under Ontogenetic framework. Histopathology comprises the final diagnosis according to the contemporary WHO classification valid at the time of diagnostic work-up, together with molecular alterations, the most frequent of which are available as a predefined list in REDCap. Radiotherapeutic and pharmacotherapeutic interventions are likewise recorded, with pharmacotherapeutic agents available via a predefined list that can be supplemented by free-text entries. From the second Surgical Visit onwards, and at every Control Visit, recurrence or progression is documented within the follow-up dimension. Recurrence denotes a new tumour after complete resection, whereas progression denotes growth of residual or unresected tumour. Both are determined on MRI according to the response criteria of the respective entity, namely RANO 2.0 for neuroepithelial tumours,[6] RANO-BM for brain metastases,[7] IPCG for primary CNS lymphoma[8] and RANO for meningiomas,[9] and the response category (complete response, partial response, stable disease or progressive disease) is recorded. In pitNETs, for which no entity-specific radiological response criteria are established, the radiological response is recorded descriptively and complemented by the biochemical status, graded on the phenotype-specific severity score before and after each intervention.[10] The date of the MRI first documenting recurrence or progression is entered, from which recurrence-free and progression-free survival are calculated automatically from the date of first diagnosis. Recurrence or progression is further localised in relation to the resection cavity and the previously involved ontogenetic units (see Ontogenetic framework). Throughout, missing information is recorded as not available (N/A). Tumour anatomy, therapy beyond surgery and recurrence patterns are all documented with reference to the ontogenetic framework, which constitutes the principal focus of the CTADb and is described in detail in the corresponding section of this manual.

A **Control Visit** records the same data as a Surgical Visit, with the exception of the surgery-related forms: follow-up clinical examination, follow-up imaging, any further therapy and any recurrence or progression. Successive Surgical and Control Visits thereby permit the longitudinal characterisation of the disease course.

Finally, the **End of Study** section documents the conclusion of longitudinal follow-up, whether through last documented contact or death, and records the date of last contact or the date of death accordingly.

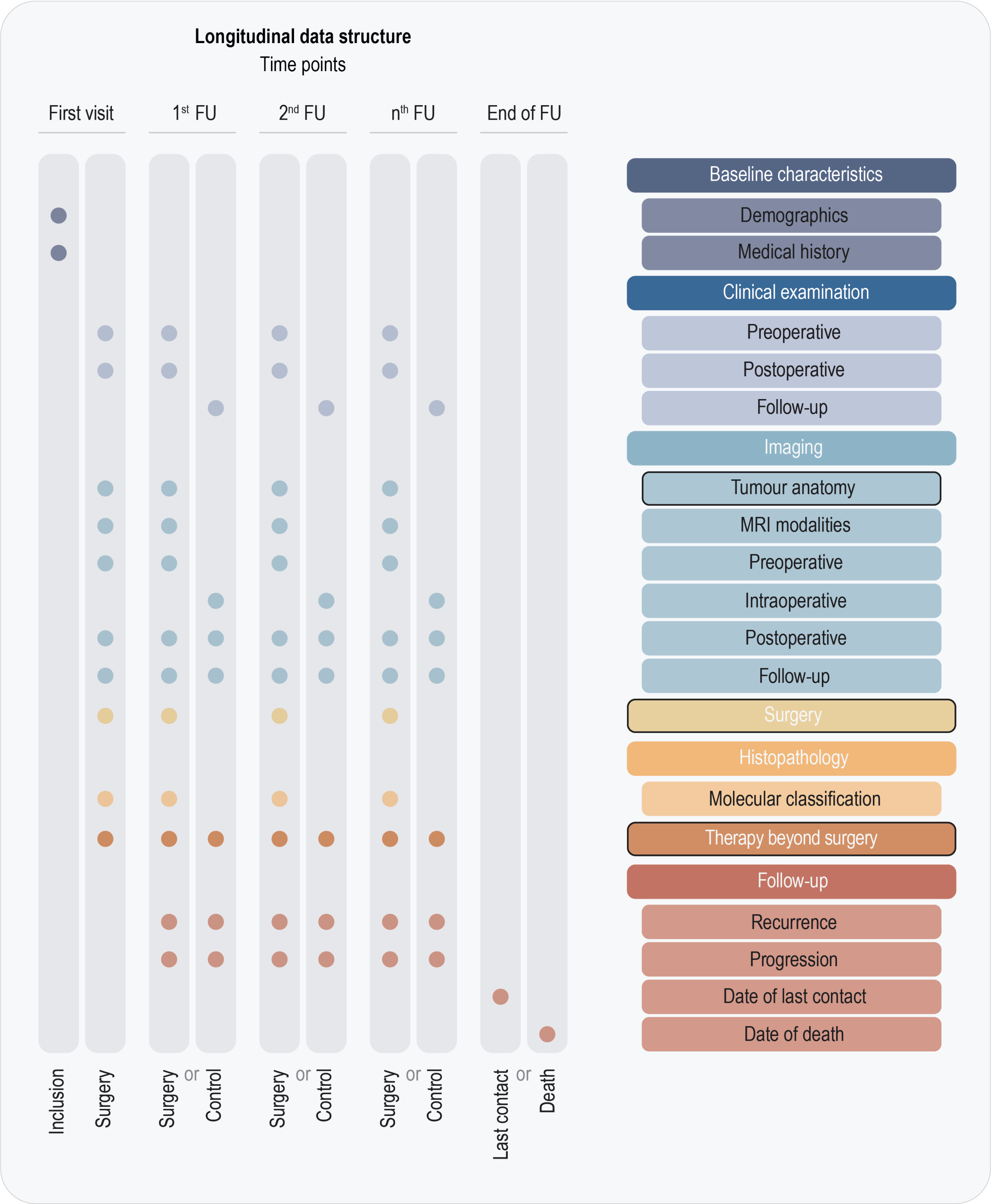



**Figure 2.** Longitudinal design of the CTADb.

##### *Quality assessment and refinement*

Data quality is assessed at three levels that differ in frequency and scope (Figure 1). First, following the application of the database to the first 200 patients, all records were reviewed once in an initial cohort review. Inconsistencies in variable definitions and instrument logic identified in this review were resolved in the data dictionary and the REDCap database, which are presented here. Second, all records are curated against the clinical and histopathological documentation, and methodological questions as well as case-specific uncertainties regarding data collection, ontogenetic assignment and anatomical staging are resolved by consensus in fortnightly case discussions, which also serve to harmonise data-entry practices. Third, a randomly selected subset of cases is reassessed independently by secondary assessors blinded to the initial assignment; disagreement that persists after discussion is adjudicated by a third reviewer not involved in either assessment. Insights arising from all three levels are incorporated into the continuous refinement of the manual and the REDCap instruments. Where a major change affects data that have already been collected, the corresponding variable is re-assessed in all previously entered records.

#### Ontogenetic framework

The ontogenetic framework constitutes the conceptual core of the CTADb. Its developmental basis, a hierarchy of radially organised ontogenetic units, is described in the protocol article and summarised in Figure 3[11].

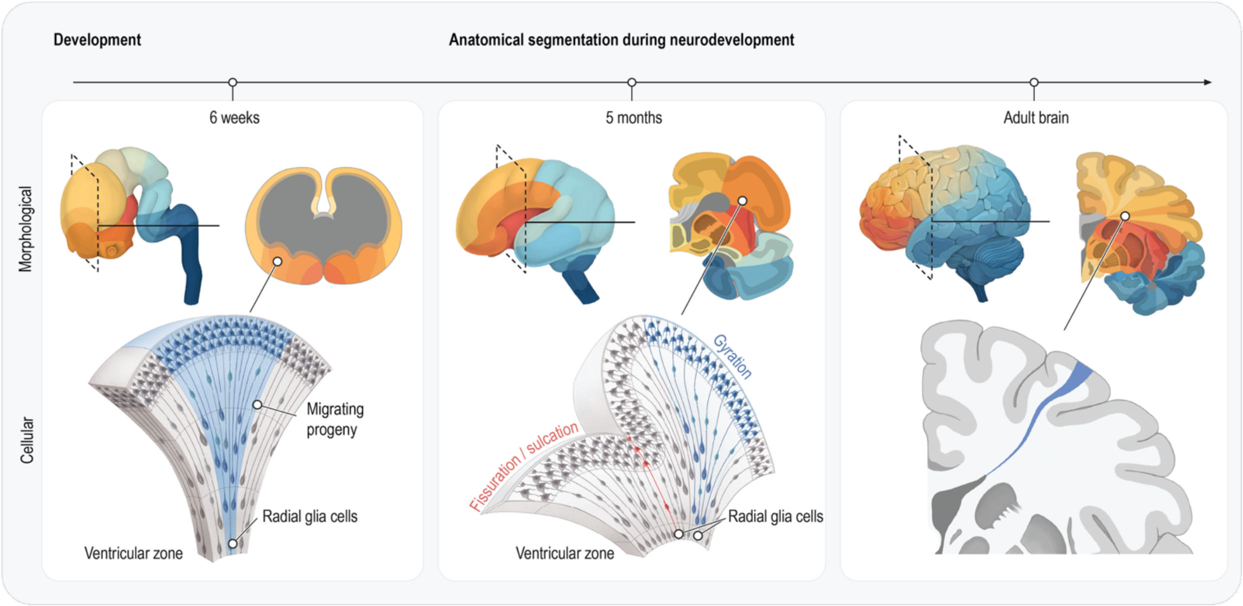


**Figure 3**. Ontogenetic framework.

Neuroepithelial tumours progress through this hierarchy in reverse, from subradial confinement through radial extension to subventricular spread and a mesenchymal CNS pattern[11,12]. This sequence forms the basis of the anatomical staging system as described in the corresponding section of the manual.

Accordingly, every case in the CTADb is parcellated ontogenetically. As no tools are currently available to perform this parcellation in an automated manner, it is carried out on a gyral basis, with each gyrus representing an ontogenetic unit. Unit boundaries are defined by inferred trajectories extending from the sulcal margins to the corresponding ventricular segments, that is, by ventriculopetal extrapolation of sulcal trajectories on MRI[11,13]. Illustrative examples are displayed in Figure 4 as well as in Akeret et al., *“The anatomy of neuroepithelial tumours”*, Supplementary Figure 1[11] and in Padevit et al., *“Neurodevelopmental Blueprint in Gliomas: Toward an Ontogenetic Multimodal Integrated Therapy”,* Figures 4 and 6[13]. This gyral approximation serves as an anatomical surrogate until an objective, CNS-wide ontogenetic parcellation has been established.

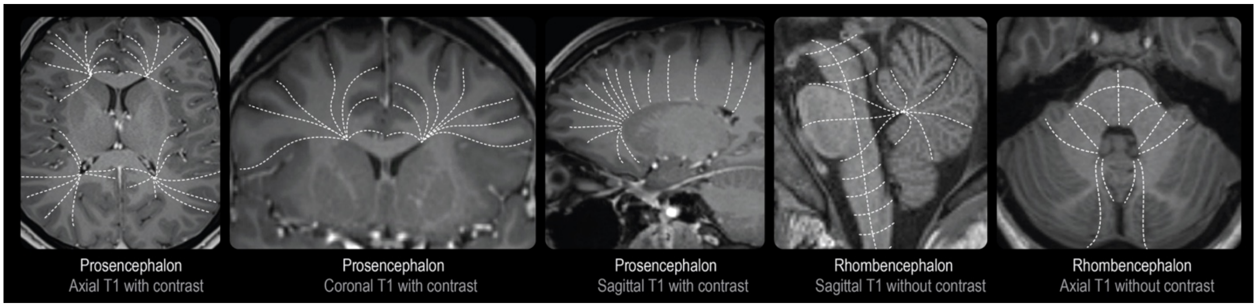


**Figure 4**. Approximated borders of ontogenetic units in a healthy brain.

Within this framework, tumour anatomy, extent of resection, recurrence and the distribution of radiotherapy are interpreted not only in relation to the tumour bulk, but also in relation to the infiltrated ontogenetic units. For each case, the units involved are documented indirectly through the recorded tumour anatomy. On this basis, surgery and radiotherapy are additionally characterised with respect to their alignment with ontogenetic anatomy. A resection is considered ontogenetically tailored when it follows the anatomical borders of the involved ontogenetic units rather than the margin of the tumour bulk. Laterally, the resection extends to the borders of the involved gyral segments, i.e. from sulcus to sulcus. Its depth is determined by the tumour extension and by surgical judgement; ontogenetic tailoring does not require resection of all involved white matter or extension to the ventricle. A resection that follows the tumour bulk irrespective of unit borders is documented as not ontogenetically tailored. Analogously, radiotherapy is assessed as to whether the irradiation field conforms to the anatomy of the infiltrated units, and recurrence and progression are localised with respect to the previously infiltrated units, both by means of the ontogenetic compartments described below.

##### *Ontogenetic compartments*

Residual tumour, recurrence or progression, metabolically active areas on FET PET and hypoxic areas on BOLD imaging within and beyond the conventional tumour bulk, and the planning target volume (PTV) of radiotherapy are each assigned to one or more of five ontogenetic compartments along the ventriculocortical axis of the involved units: cortical/subcortical (cortex and adjacent subcortical white matter); gyral (white matter of the gyral unit, recorded as lateral/medial resection margin where the finding is in contact with the resection cavity); periventricular (white matter adjacent to the ventricular segment of the unit, without spread along the ventricular wall);

subventricular (spread along the ventricular wall, corresponding to AS2); and mesenchymal (mesenchymal CNS pattern, corresponding to AS3), the latter further specified by its route of spread along white matter tracts, leptomeningeal or perivascular, through the CSF or haematogenous. Several compartments may be selected.

Each recurrence or progression after surgery is localised in three steps: first, whether it is in contact with the resection cavity; second, if it is not, whether it lies within or outside the ontogenetic unit of the operated tumour; third, the compartments it occupies, including the route of any mesenchymal spread. In tumours that have not been operated, only the compartments are recorded.

For radiotherapy, the compartments included in the PTV are recorded from the radiotherapy plan and report, so that the irradiation field can be related to the anatomy of the infiltrated units and to the subsequent pattern of recurrence.

#### Tumour anatomy

In keeping with the hierarchical organisation of ontogenetic units, tumour anatomy is recorded in successive layers of increasing granularity: involvement is first documented at the lobar level, then refined to the gyral level and finally specified in further anatomical detail. This modular structure allows the ontogenetic units, which are currently approximated on a gyral basis, to be reconstructed from the recorded anatomy at any later stage. All anatomical structures are precoded in REDCap at each level, so that tumour anatomy, including the laterality of each involved structure, is entered exclusively by selecting the corresponding checkboxes. In addition, tumour volume is recorded for every case, separately for the contrast-enhancing and the non-enhancing T2/FLAIR-hyperintense component of intra-axial tumours and for the contrast-enhancing tumour of extra-axial tumours, either by volumetric segmentation, which provides the most accurate measurement, or by approximation using the ellipsoid formula ($V = \pi/6 \times a \times b \times c$, where $a$, $b$ and $c$ denote the three orthogonal diameters; calculator available at https://pcheng.org/calc/ellipsoid); the method is recorded for each measurement. Anatomical structures are designated according to the definitions of Yaşargil[14] and Al-Mefty[15]. The anatomical boundaries of each structure follow those described in Akeret et al., *Topographic volume-standardization atlas of the human brain*, Supplementary File 11[16]. Anatomical reference resources are provided at the end of this manual.

In patients with multiple or multifocal lesions, all lesions are documented jointly at each visit: the anatomical fields record every involved structure, the number of brain metastases is recorded separately, and the anatomical stage is determined by the most advanced feature across all lesions.

Extra-axial tumours are documented according to the anatomical definitions of Al-Mefty[15]. As they arise outside the brain parenchyma, they are not assigned to ontogenetic units; instead, each tumour is assigned to the embryological territory of the meninges at its dural attachment; neural crest-derived meninges cover the anterior convexity, falx, lateral skull base and tentorium; paraxial mesoderm-derived meninges cover the anterior and central skull base and the posterior convexity; and dorsal mesoderm-derived meninges cover the dorsal posterior fossa. Where the dural attachment spans more than one territory, both territories are noted; the dominant territory is defined as the one of the main dural attachment. Where preoperative digital subtraction angiography is available, all feeding branches are recorded by vascular territory (external carotid, internal carotid and vertebral artery, dural branches of the superior cerebellar and posterior cerebral arteries, and pial supply), together with the dominant feeder, defined as the branch supplying the largest proportion of the tumour blush. The laterality of supply, the intensity of the tumour blush and the patency of the adjacent venous sinus are additionally recorded. Preoperative embolisation is documented with the embolised branches.

PitNETs are interpreted through the developmental cytoarchitecture of the adenohypophysis, which derives from Rathke's pouch.[10] Its progenitors are committed by TPIT to corticotroph cells, by PIT-1 to somatotroph, lactotroph and thyrotroph cells, and by SF-1 to gonadotroph cells; corticotroph cells are concentrated in the central wedge of the gland and somatotroph and thyrotroph cells in the lateral wings.[17–19] Secretory pitNETs of these lineages preferentially arise in the corresponding sector. On the preoperative coronal MRI, the adenohypophysis is therefore divided into the right lateral wing, the central wedge and the left lateral wing, and each sector is assessed for displacement (mass effect with preserved sector signal) and invasion (signal change replacing the sector), which may coexist. Cavernous sinus invasion and the percentage of internal carotid artery encasement are assessed separately for each side, and the Knosp grade is recorded as the reference standard.[20] The extent of resection is documented on five coronal compartments: the right medial cavernous sinus wall, the right third, the central wedge, the left third and the left medial cavernous sinus wall.[10]

#### Anatomical Staging

The rationale and validation of anatomical staging (AS), a predictor of survival in adult-type diffuse gliomas and H3 G34-mutant diffuse hemispheric gliomas, are described in the protocol article and the original studies[12,21]. At present, the staging system is applicable to neuroepithelial tumours only; pitNETs are staged with an entity-specific Stage 0–IV system.[10]

Three anatomical stages are distinguished (Figure 5). AS1 comprises tumours without subventricular spread or a mesenchymal pattern, which are substaged according to their extent relative to the ontogenetic unit, defined on a gyral basis. Subradial confinement includes *in situ* tumours, which are confined to a small, discrete area such as the cortex or the ventricular wall, and subgyral tumours, which involve part of the ontogenetic unit without affecting it entirely. Radial confinement includes gyral tumours, which involve the entire ontogenetic unit, and supragyral tumours, which extend beyond the gyral unit. AS2 is defined by transverse subventricular tumour spread, which may remain confined to individual ventricular segments (segmentally confined subventricular spread) or extend diffusely along the ventricular system (diffuse subventricular spread). AS3 comprises tumours with a mesenchymal CNS pattern, namely perivascular invasion, leptomeningeal infiltration, CSF spread, internal capsule invasion or callosal infiltration, as well as tumours with systemic metastases.

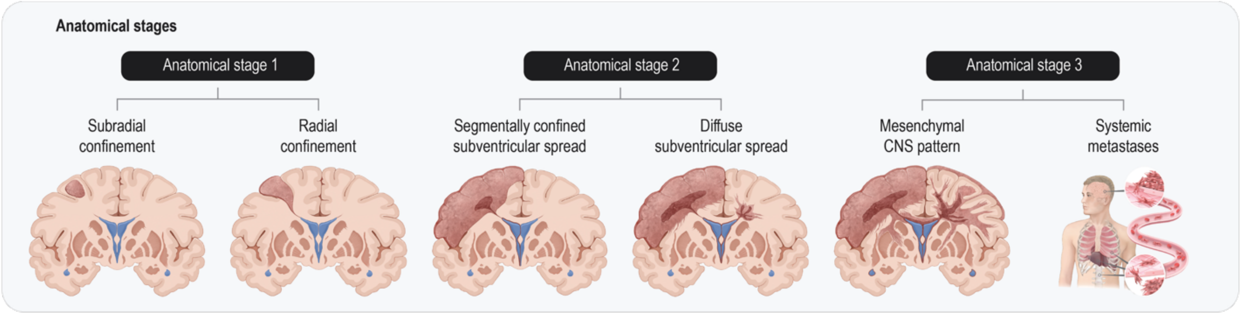


**Figure 5**. The anatomical staging of neuroepithelial brain tumours.

Staging follows a hierarchical, top-down workflow (Figure 6). Criteria for AS3 are assessed first; if none is met, the criteria for AS2 are evaluated, and only if both are negative is the tumour assigned to AS1, within which it is further substaged according to its extent along the ventriculocortical axis. The anatomical stage is therefore determined by the highest stage for which at least one criterion is fulfilled. Staging relies exclusively on radiological criteria; histopathological and cytological findings are not considered. To standardise this process, a checklist operationalises each criterion with its imaging features and the most frequent pitfalls. Anatomical staging is performed at every Surgical and Control Visit, so that changes in anatomical stage over the course of the disease are captured.

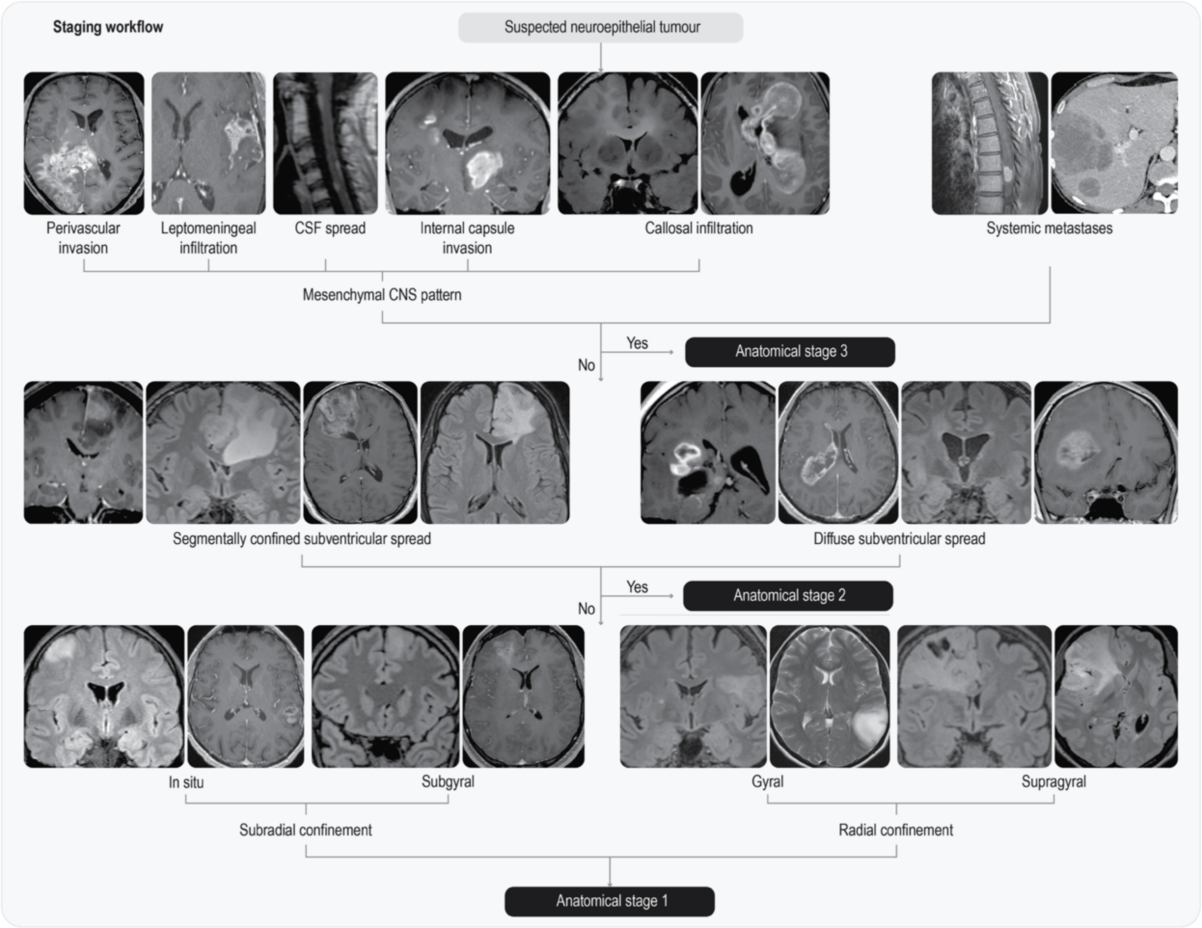



**Figure 6**. Workflow through the anatomical staging system.

### Anatomical staging checklist

| **Anatomical stage 3 (AS3):** Mesenchymal pattern or systemic spread<br>Step 1 of 3 · AS3 applies if at least one question is answered with “yes”. | Yes | No |
| --- | --- | --- |
| **Mesenchymal CNS Pattern** | | |
| **Is there perivascular invasion?**<br>• Tumour tracking along the perivascular spaces (Best visible on T1 with CE and FLAIR) | ☐ | ☐ |
| **Is there leptomeningeal infiltration?**<br>• Sulcal enhancement (Best seen on T1 with CE and FLAIR signal along the cortical sulci)<br>• Pia-arachnoid invasion | ☐ | ☐ |
| **Is there CSF spread?**<br>• Nodular enhancement along the ventricular walls or spine<br>• Drop metastases on spinal MRI | ☐ | ☐ |
| **Is the internal capsule invaded?**<br>• Any tumour infiltration within the internal capsule | ☐ | ☐ |
| **Is there callosal infiltration?**<br>• Signal change through the body or central fibres of the corpus callosum<br>• Butterfly glioma pattern (tumour crossing of the midline via central callosal fibres)<br>*CAVE: Distinguish from subventricular spread along the undersurface of the corpus callosum (AS2)* | ☐ | ☐ |
| **Systemic metastases** | | |
| **Are there systemic metastases?**<br>• Extracranial tumour manifestations on imaging | ☐ | ☐ |

| **Anatomical stage 2 (AS2):** Subventricular spread<br>Step 2 of 3 · AS2 applies if at least one question is answered with “yes”. | Yes | No |
| --- | --- | --- |
| **Segmentally confined subventricular spread** | | |
| **Is there segmentally confined subventricular spread?**<br>• Subventricular infiltration along a distinct segment of the ventricular system<br>• Best seen on T1 with/without CE and FLAIR/T2<br>*CAVE: Focal ventricular contact (without subventricular infiltration) counts as AS1* | ☐ | ☐ |
| **Diffuse subventricular spread** | | |
| **Is there diffuse subventricular spread?**<br>• Subventricular spread along more than one ventricular segment | ☐ | ☐ |

| **Anatomical stage 1 (AS1):** No subventricular spread or mesenchymal pattern<br>Step 3 of 3 · Select the one substage that applies. The ontogenetic unit is defined on a gyral basis. | Yes | No |
| --- | --- | --- |
| **Subradial confinement** | | |
| **In situ**<br>• Tumour confined to a small, discrete area without filling the unit, e.g. confined to the cortex in neuroepithelial tumours or to the ventricular wall in ependymal tumours | ☐ | ☐ |
| **Subgyral**<br>• Tumour involves part of the ontogenetic unit without affecting the entire unit | ☐ | ☐ |
| **Radial confinement** | | |
| **Gyral**<br>• Tumour involves the entire ontogenetic unit | ☐ | ☐ |
| **Supragyral**<br>• Tumour extends beyond the entire ontogenetic unit | ☐ | ☐ |

##### *Anatomical staging of pitNETs*

Secretory pitNETs are staged with a type-specific system that, analogous to the T component of the TNM classification, derives a single ordinal stage from the anatomical extent on MRI (Figure 7).[10] Stage 0 (in situ) denotes biochemically active but radiologically occult disease. Stage I (locally confined) denotes unicompartmental disease confined to the sector of origin; it is not substaged in Cushing's disease, whereas PIT-1-lineage tumours are substaged into displacement only, without invasion (Ia), and invasion of one sector (Ib). Stage II (locally advanced) denotes intrasellar disease involving two (IIa) or three (IIb) sectors. Stage III denotes invasion of the medial cavernous sinus with encasement of less than 50% of the internal carotid artery circumference, and Stage IV encasement of 50% or more, which usually corresponds to extension into the lateral cavernous sinus. In Cushing's disease, Stage 0 is additionally substaged by IPSS into non-lateralising (0a) and lateralising (0b) disease. As in neuroepithelial tumours, staging follows a hierarchical, top-down workflow: the criteria for Stage IV are assessed first, followed by those for Stages III, II and I, and a biochemically active tumour that fulfils none of them is assigned to Stage 0. The stage is therefore determined by the highest stage whose criteria are fulfilled, and it is assigned at every visit.[10] A checklist operationalises each step with its imaging features and the most frequent pitfalls.

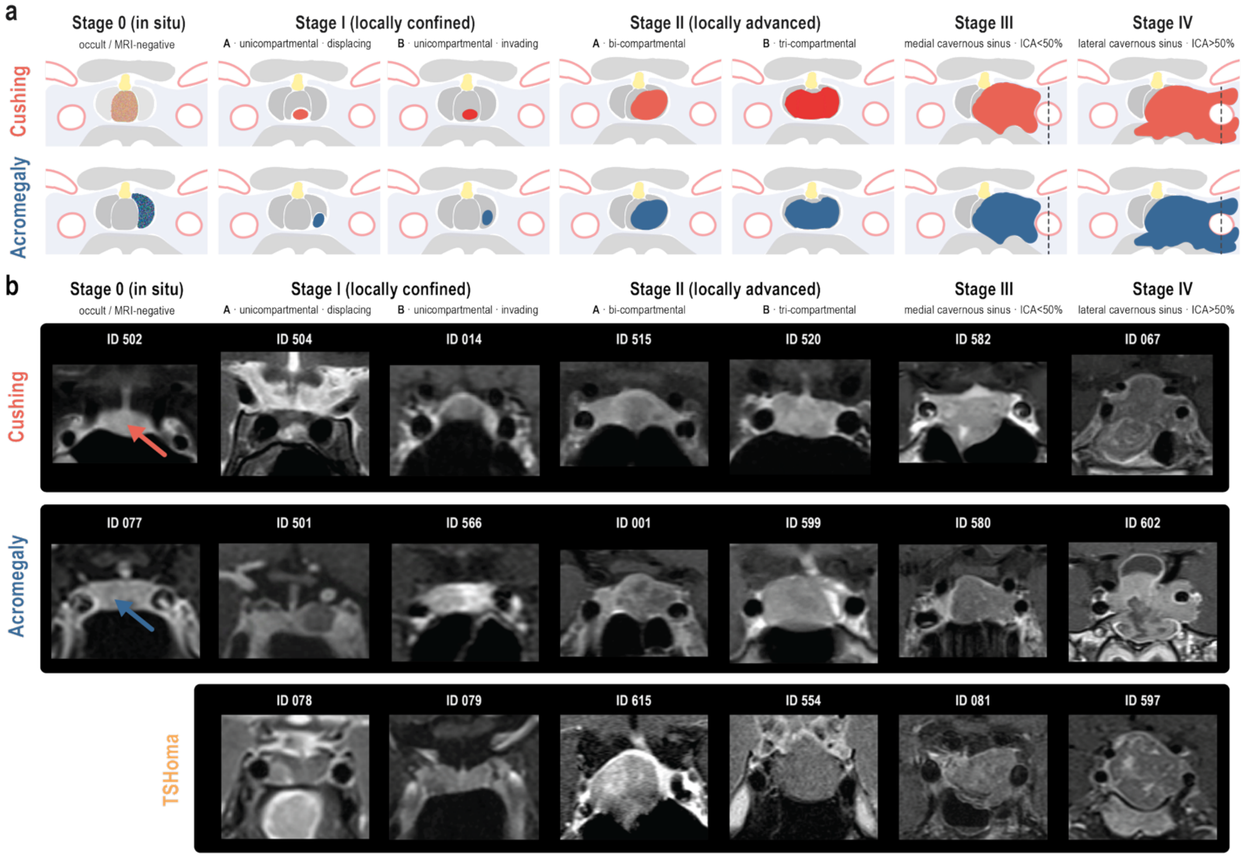


**Figure 7.** The anatomical staging of secretory pitNETs in coronal schematics (a) and representative MRI (b). Modified from “Anatomical Phenotyping and Staging of Secretory Pituitary Neuroendocrine Tumours” by Akeret et al.[10]

### pitNET anatomical staging checklist

| **pitNET Stage IV: Extensive extrasellar disease**<br>Step 1 of 5 · Stage IV applies if the question is answered with “yes” for either side. | **Yes** | **No** |
| --- | --- | --- |
| **Internal carotid artery encasement** | | |
| **Is 50% or more of the internal carotid artery circumference encased?**<br>• Percentage of the vessel circumference in contact with tumour at the affected level<br>• Assessed separately for the right and left side on coronal MRI<br>• Corresponds to extension into the lateral cavernous sinus (usually Knosp grade 2–4) | ☐ | ☐ |

| **pitNET Stage III: Limited extrasellar disease**<br>Step 2 of 5 · Stage III applies if the question is answered with “yes” for either side. | **Yes** | **No** |
| --- | --- | --- |
| **Medial cavernous sinus** | | |
| **Is the medial cavernous sinus wall invaded?**<br>• Tumour signal beyond the medial wall of the cavernous sinus, assessed on the MRI sequences<br>• Internal carotid artery encasement below 50% (usually corresponds to Knosp grade 1)<br>*CAVE: Mere displacement of the medial wall without tumour within the cavernous sinus counts as intrasellar disease* | ☐ | ☐ |

| **pitNET Stage II: Locally advanced, multicompartmental intrasellar disease**<br>Step 3 of 5 · Stage II applies if two or more sectors are invaded. | **Yes** | **No** |
| --- | --- | --- |
| **Sectors: right lateral wing, central wedge, left lateral wing** | | |
| **IIa · Bi-compartmental**<br>• Two sectors invaded<br>*CAVE: Invasion = tumour signal replacing the sector; displacement alone (mass effect with preserved sector signal) does not count* | ☐ | ☐ |
| **IIb · Tri-compartmental**<br>• All three sectors invaded | ☐ | ☐ |

| **pitNET Stage I: Locally confined, unicompartmental disease**<br>Step 4 of 5 · Stage I applies if the tumour is confined to a single sector. In Cushing’s disease, Stage I is not substaged. | **Yes** | **No** |
| --- | --- | --- |
| **Central wedge (corticotroph) or lateral wing (PIT-1 lineage)** | | |
| **Ia · Unicompartmental, displacing (PIT-1 lineage only)**<br>• Tumour within one sector, displacing the surrounding gland with preserved signal<br>• No sector invaded<br>*CAVE: Displacement of an adjacent sector without invasion remains Stage I* | ☐ | ☐ |
| **Ib · Unicompartmental, invading (PIT-1 lineage only)**<br>• Tumour signal replaces part or all of one sector<br>• Adjacent sectors not invaded | ☐ | ☐ |

| **pitNET Stage 0: In situ, radiologically occult disease**<br>Step 5 of 5 · For Cushing’s disease only, select the corresponding substage. | **Yes** | **No** |
| --- | --- | --- |
| **Inferior petrosal sinus sampling (Cushing’s disease only)** | | |
| **0a · Non-lateralising**<br>• Central source (central-to-peripheral ACTH ratio ≥2 at baseline or ≥3 after stimulation) with inter-sinus ratio below 1.4 | ☐ | ☐ |
| **0b · Lateralising**<br>• Inter-sinus ACTH ratio ≥1.4 | ☐ | ☐ |

### Appendix: Imaging guidance and educational resources

This chapter compiles educational resources and provides a practical introduction to the interpretation of MRI data for the purposes of the CTADb. It is intended as a reference for data entry and anatomical staging and does not replace formal neuroradiological assessment and training.

#### Understanding MRI

Neuroepithelial tumours exhibit a wide spectrum of appearances on MRI and may interact with the surrounding brain through infiltration, displacement and/or associated vasogenic oedema. Distinguishing radiologically visible tumour from infiltrated brain tissue, oedema and unaffected parenchyma can therefore be challenging.

Depending on tumour biology and grade, some entities, such as glioblastoma, IDH-wildtype, diffusely infiltrate the surrounding brain, rendering the full extent of infiltration difficult to determine on MRI. Vasogenic oedema may coexist with infiltrating tumour and is often indistinguishable from non-enhancing tumour on conventional sequences.

Moreover, not all neuroepithelial tumours demonstrate contrast enhancement. Multiple MRI sequences must therefore be evaluated to identify and characterise the radiologically visible tumour extent. Principal challenges in interpretation include oedema, infiltration versus displacement of brain tissue, pseudoprogression, T2 shine-through, imaging artefacts and anatomical variants. The following sections outline the relevant MRI sequences, their interpretation, limitations and potential pitfalls.

##### *Imaging sequences and modalities*

To identify and delineate the radiologically visible tumour extent accurately, all available and relevant MRI sequences must be reviewed together rather than interpreted in isolation, as each provides complementary information on distinct tumour components and on changes in the surrounding tissue. Likewise, each sequence should be assessed in all three planes (axial, sagittal and coronal), as only their combination permits a three-dimensional understanding of the tumour and its spatial pattern. The sequences most frequently used for systematic tumour assessment are pre-contrast and post-contrast T1-weighted imaging, T2-weighted imaging, FLAIR and diffusion-weighted imaging (DWI) with the corresponding apparent diffusion coefficient (ADC) map. Depending on availability and the clinical question, susceptibility-weighted imaging (SWI/T2*) and perfusion-weighted imaging may provide additional information.

**T1-weighted imaging, pre-contrast.** This sequence provides high-resolution anatomical information. CSF and oedema are typically hypointense, whereas fat and, depending on their age, certain blood products appear hyperintense; grey matter is hypointense relative to white matter. Owing to its high spatial resolution and grey–white matter contrast, it is particularly suited to delineating gyral and sulcal anatomy and the contours of the ventricular system, underpinning its value to estimate ontogenetic unit borders. It also serves as the anatomical baseline and allows intrinsic T1 hyperintensity to be distinguished from true contrast enhancement.

**T1-weighted imaging, post-contrast.** Gadolinium enhancement reflects disruption of the blood–brain barrier and highlights regions that may correspond to biologically active tumour components. It is particularly suited to depicting enhancing tumour margins, necrotic cores and leptomeningeal, ependymal or nodular subependymal enhancement. Enhancement does not, however, delineate the entire tumour extent: infiltrating tumour may extend beyond the enhancing region, and some tumours or tumour components show little or no enhancement.

**T2-weighted imaging.** This sequence is highly sensitive to increased tissue water content. CSF, oedema, cystic components and many tumours are hyperintense, and white matter is hypointense relative to grey matter. It is particularly suited to assessing cortical involvement, cystic components, vascular flow voids and the relationship of the tumour to the CSF spaces. Its high sensitivity is offset by limited specificity, as T2 hyperintensity alone cannot reliably distinguish infiltrating tumour from vasogenic oedema.

**FLAIR (fluid-attenuated inversion recovery).** This T2-weighted inversion-recovery sequence suppresses the signal of free CSF, increasing the conspicuity of abnormalities adjacent to the ventricles and sulci, whereas pathologically increased tissue water remains hyperintense. It is particularly suited to depicting non-enhancing infiltration in the subventricular zone and along the corpus callosum. FLAIR is essential for assessing non-enhancing tumour components and the extent of peritumoural signal abnormality. Its hyperintensity is sensitive but non-specific and may represent infiltrating tumour, vasogenic oedema, gliosis, ischaemia or treatment-related change, so that it must be interpreted together with the other sequences.

**DWI and ADC (diffusion-weighted imaging and apparent diffusion coefficient).** These sequences reflect the mobility of water molecules within tissue. Restricted diffusion is characterised by high DWI signal with correspondingly low ADC; reduced ADC may indicate increased cellularity, whereas vasogenic oedema generally shows increased ADC. These sequences are particularly suited to identifying highly cellular tumour components and perioperative ischaemia. DWI/ADC thus provides complementary information on cellularity but cannot alone distinguish infiltrating tumour from oedema, and DWI must always be read together with the ADC map to separate true restricted diffusion from T2 shine-through.

**BOLD (blood oxygenation level-dependent) imaging.** This T2*-weighted technique detects haemodynamic changes through the paramagnetic properties of deoxyhaemoglobin and thus reflects tissue function rather than structure. BOLD cerebrovascular reactivity may reveal impaired vascular responsiveness in peritumoural tissue that appears normal on conventional MRI, potentially indicating tumour involvement beyond the radiologically visible tumour. As neurovascular uncoupling and susceptibility artefacts may confound the signal, BOLD findings must always be interpreted together with structural MRI; where available, tumour anatomy is additionally recorded separately for this modality.

**$^{18}$F-FET PET (O-(2-[$^{18}$F]fluoroethyl)-L-tyrosine positron emission tomography).** This amino acid PET technique visualises tumour-associated amino acid uptake and thereby complements the structural information provided by MRI. Areas of increased FET uptake may indicate metabolically active tumour tissue, including components that do not enhance on MRI, and FET-PET therefore informs tumour delineation, biopsy and treatment planning, and the assessment of suspected progression or recurrence. Where available, it should be reviewed alongside the corresponding MRI sequences, as it may reveal tumour involvement not apparent on structural MRI alone; in such cases, tumour anatomy is additionally recorded separately for this modality.

*Grade-associated MRI phenotypes of adult-type diffuse gliomas*

The MRI appearance of adult-type diffuse gliomas varies with tumour type, molecular profile and CNS WHO grade. Contrast enhancement, necrosis, diffusion characteristics and the extent and pattern of T2/FLAIR signal abnormality may differ between tumour types and grades, so that knowledge of the suspected diagnosis is important when delineating the radiologically visible tumour extent. Nevertheless, substantial overlap exists between grades, and imaging characteristics alone should not be used to infer CNS WHO grade[22].

*Adult-type diffuse glioma, CNS WHO grade 2. Astrocytoma, IDH-mutant and Oligodendroglioma, IDH-mutant and 1p/19q-codeleted.*

- **Signal characteristics:** predominantly T2/FLAIR hyperintense and typically T1 hypointense.
- **Enhancement:** usually absent in astrocytoma, IDH-mutant. Mild or focal enhancement may occur, particularly in oligodendroglioma, and does not by itself indicate CNS WHO grade 3.
- **Astrocytoma phenotype:** often relatively homogeneous and well defined. The T2–FLAIR mismatch sign (homogeneous hyperintensity on T2-weighted images with central signal drop-out and a thin rim of residual hyperintensity on T2-weighted FLAIR images) is highly specific but insensitive for astrocytoma, IDH-mutant.
- **Oligodendroglioma phenotype:** typically more heterogeneous and less well defined, with a characteristic tendency towards calcification, which is better demonstrated on CT.
- **Higher-grade features:** necrosis, marked enhancement and prominent peritumoural oedema are generally absent or less pronounced.

As grade 2 diffuse gliomas are predominantly non-enhancing and generally associated with little vasogenic oedema, the T2/FLAIR abnormality serves as the default radiologically visible tumour extent in untreated tumours. This is an imaging convention rather than histological proof that the entire abnormality contains tumour. On postoperative and follow-up imaging, T2/FLAIR abnormalities may additionally reflect oedema, gliosis, ischaemia or treatment-related change, and must be interpreted in the context of the complete MRI examination, clinical information and serial imaging. Non-enhancing tumour is generally T1 hypointense; T1-weighted images should be correlated with T2/FLAIR when assessing lesion boundaries, although signal intensity alone cannot reliably separate infiltrating tumour from oedema.

**CTADb convention.** In untreated CNS WHO grade 2 diffuse glioma, the T2/FLAIR abnormality defines the radiologically visible tumour extent unless multimodal or serial imaging provides convincing evidence of a non-tumoural component. The T2/FLAIR abnormality is recorded as the non-enhancing volume, and any enhancing component is recorded separately.

*Adult-type diffuse glioma, CNS WHO grade 3. Astrocytoma, IDH-mutant and Oligodendroglioma, IDH-mutant and 1p/19q-codeleted.*

- **Overall pattern:** grade 3 tumours may closely resemble their grade 2 counterparts, and MRI alone cannot reliably establish grade.
- **Astrocytoma phenotype:** may be indistinguishable from grade 2, but more frequently shows T2 heterogeneity and contrast enhancement.
- **Oligodendroglioma phenotype:** similar to grade 2, with heterogeneous signal, ill-defined margins, cystic components and calcification; enhancement is more frequent but remains variable.
- **Enhancing and non-enhancing components:** may coexist; the enhancing component must not be assumed to represent the entire tumour.
- **Overlap with grade 4:** grade 3 astrocytoma, IDH-mutant, may occasionally show features overlapping with higher-grade gliomas, such as nodular or patchy contrast enhancement, increased perfusion (rCBV), restricted diffusion or marked perifocal oedema. Central necrosis with ring enhancement, in contrast, favours CNS WHO grade 4.

Post-contrast T1 and T2/FLAIR are evaluated together: post-contrast T1 depicts the enhancing component, whereas T2/FLAIR captures the non-enhancing component and the surrounding signal abnormality. Where both are present, both contribute to the radiologically visible tumour extent. T2/FLAIR abnormalities should not automatically be attributed to tumour, particularly on postoperative and follow-up examinations.

**CTADb convention.** In CNS WHO grade 3 diffuse glioma, both the enhancing component on post-contrast T1 and the non-enhancing component on T2/FLAIR are assessed; enhancement alone does not represent the radiologically visible tumour. Both components are recorded as separate volumes.

*Adult-type diffuse glioma, CNS WHO grade 4. Glioblastoma, IDH-wildtype; Astrocytoma, IDH-mutant.*

- **Classic glioblastoma phenotype:** thick, irregular or nodular enhancement surrounding a central non-enhancing core, frequently accompanied by extensive T2/FLAIR hyperintensity, vasogenic oedema and mass effect.
- **Central necrosis:** in the ring-enhancing phenotype, the non-enhancing core usually represents necrosis and is generally T1 hypointense and T2/FLAIR hyperintense.
- **Additional features:** diffusion restriction, increased perfusion and intratumoural haemorrhage may occur.

- **Important exception:** tumours fulfilling the molecular criteria for glioblastoma, IDH-wildtype, may lack necrosis and microvascular proliferation and may radiologically resemble a lower-grade diffuse glioma.
- **Astrocytoma, IDH-mutant, grade 4:** imaging is variable. Necrosis and enhancement may resemble glioblastoma; however, since grade 4 may be assigned on the basis of homozygous CDKN2A/B deletion alone, in the absence of necrosis or microvascular proliferation, some tumours may appear radiologically similar to lower-grade astrocytomas.

Enhancement is identified by comparing pre- and post-contrast T1-weighted images and defines the operational enhancing tumour extent, but not the full extent of infiltration. In glioblastoma, IDH-wildtype, the surrounding T2/FLAIR abnormality contains a variable and conventionally indeterminable mixture of vasogenic oedema and non-enhancing infiltrating tumour and should therefore not automatically be classified as tumour invasion. In astrocytoma, IDH-mutant, grade 4, a substantial non-enhancing component may persist, and both components should be considered.

**CTADb convention.** The contrast-enhancing abnormality on post-contrast T1 defines the operational enhancing tumour extent. The surrounding T2/FLAIR abnormality is evaluated for non-enhancing tumour but is not automatically classified as tumour invasion; in predominantly non-enhancing grade 4 tumours, T2/FLAIR becomes decisive. The enhancing and the non-enhancing component are recorded as separate volumes.

*Supportive advanced imaging in CNS WHO grades 3 and 4*

Diffusion restriction and increased perfusion may support, but are not specific for, the presence of tumour: increased cellularity may produce restricted diffusion, and increased perfusion may reflect tumour vascularity. Diffusion and perfusion MRI, MR spectroscopy and amino acid PET may provide complementary information when conventional MRI is inconclusive, particularly regarding tumour extent and the distinction between progression and treatment-related change. These findings must always be interpreted together with conventional MRI, clinical information and serial imaging; they are not incorporated into RANO 2.0 as stand-alone criteria for progression[6].

##### *Interpretive pitfalls and longitudinal imaging*

**T2 shine-through on DWI.** The DWI signal depends on both the intrinsic T2 signal of the tissue and the diffusion of water molecules. Markedly T2-hyperintense tissue, such as oedema or cystic change, may therefore appear hyperintense on DWI in the absence of true diffusion restriction, a phenomenon termed T2 shine-through. The ADC map must therefore always be reviewed: true restriction shows high DWI signal with correspondingly low ADC, whereas T2 shine-through shows high DWI signal with normal or increased ADC. Thus, DWI hyperintensity alone does not establish diffusion restriction; it must be confirmed by a corresponding reduction in ADC.

##### *Postoperative and serial imaging*

Early postoperative MRI documents residual enhancing and non-enhancing abnormalities, although blood products, ischaemia and oedema may complicate its interpretation. MRI within 48 hours of surgery, including DWI to identify perioperative ischaemia, is recommended for assessing the extent of resection[6]. Serial imaging may clarify an equivocal abnormality: subsequent growth or new enhancement supports the presence of tumour, whereas stability or regression favours oedema or treatment-related change. Neither finding is conclusive in isolation, and both must be interpreted in the clinical and therapeutic context.

##### *Pseudoprogression*

Pseudoprogression denotes apparent radiological worsening after treatment that does not reflect true tumour progression. It typically manifests as new or increasing contrast enhancement, which may be accompanied by an increase in T2/FLAIR abnormality, and is most frequent within the first 12 weeks after completion of radiotherapy. Under RANO 2.0, progression within this period is generally established only on confirmatory repeat MRI, by new enhancement outside the high-dose radiation field, or by unequivocal histopathological evidence[6]. As treatment-related changes may also occur later, interpretation should take into account treatment timing, clinical status, corticosteroid use and serial imaging. Thus**,** within the first 12 weeks after radiotherapy, new or increasing enhancement should be interpreted with caution where pseudoprogression remains plausible; a single MRI may be insufficient to establish true progression.

### Educational Resources

A comprehensive understanding of neuroanatomy, neuroradiology, and neuroembryology is essential for working with the CTADb. The following literature and educational resources provide a starting point for building this knowledge base.

| Resource | Format | Focus |
| --- | --- | --- |
| **Neuroanatomy** *Intracranial anatomy and three-dimensional spatial relationships* | | |
| Yaşargil, Microneurosurgery IVA | Book | Surgical anatomy of CNS tumours |
| Al-Mefty, Al-Mefty's Meningiomas | Book | Meningioma anatomy by site of origin |
| Rhoton Collection | Online | Microsurgical anatomy |
| UpSurgeon Head Atlas | Atlas | 3D head and brain anatomy |
| Functional Neuroanatomy | Online | Interactive 3D neuroanatomy |
| Allen Brain Atlas | Atlas | Reference atlases of the human brain |
| G. C. Ribas, video series | Video | Sulcal and microsurgical anatomy |
| Nousedu | Online | Teaching platform, nous laboratory |
| **Neuroembryology** *Developmental principles underlying adult CNS anatomy* | | |
| Nieuwenhuys, The Human Central Nervous System | Book | Structure and development of the CNS |
| Neuroembryology, video series | Video | Development of the nervous system |
| Embryology.ch | Online | Organogenesis of the nervous system |
| UNSW – Neural System Development | Online | Neural development by stage |
| Nousedu | Online | Teaching platform, nous laboratory |
| **Neuroradiology** *Systematic MRI assessment and tumour imaging characteristics* | | |
| The Radiology Assistant | Online | Systematic brain tumour imaging |
| Radiopaedia | Online | Case-based neuroradiology reference |
| The Neuroradiologist, video series | Video | Neuroradiological interpretation |
| Nousedu | Online | Teaching platform, nous laboratory |
