## Supplementary_file4_caseexamples for "Tumours in their developmental context: the Central Nervous System Tumour Anatomy Database"

**A** Atypical meningioma, CNS WHO grade 2

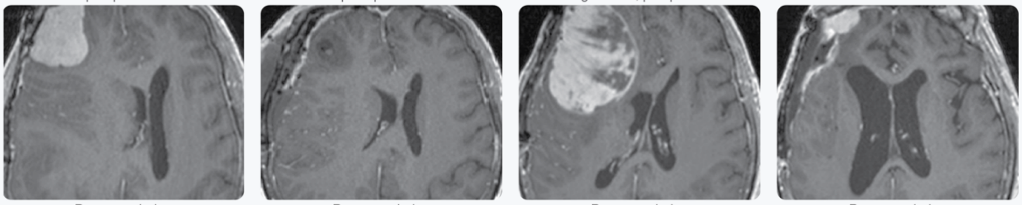

| **Encounters** | First visit<br>preoperative | First visit<br>postoperative | 38-month FU<br>surgical visit, preoperative | 41-month FU<br>control visit |
| --- | --- | --- | --- | --- |
| | Prosencephalon<br>Axial T1 with contrast | Prosencephalon<br>Axial T1 with contrast | Prosencephalon<br>Axial T1 with contrast | Prosencephalon<br>Axial T1 with contrast |
| **Data documented** | | | | |
| Baseline characteristics | 70s / female / no prior diagnosis | | | |
| Clinical examination | Focal epileptic seizure | No neurological deficit | No neurological deficit | No neurological deficit |
| Imaging | Neural crest origin<br>Right frontal convexity lesion | Microscopic tumour remnants | Tumour progression | Tumour progression |
| Surgery | | Simpson grade IV resection | Simpson grade IV resection | |
| Histopathology | | Atypical meningioma,<br>CNS WHO grade 2 | | |
| Therapy beyond surgery | | | Radiotherapy 60Gy / $^{177}$Lu-DOTATATE | No new adjuvant therapy |
| Follow-up | | | Progression-free survival 38 months | Time to next progression 3 months |

**B** Melanoma metastasis

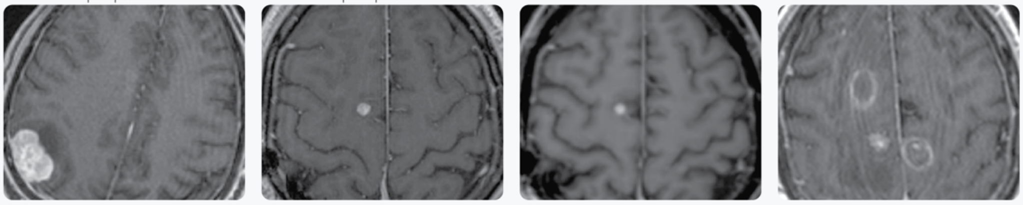

| **Encounters** | First visit<br>preoperative | First visit<br>postoperative | 5-month FU<br>control visit | 12-month FU<br>control visit |
| --- | --- | --- | --- | --- |
| | Prosencephalon<br>Axial T1 with contrast | Prosencephalon<br>Axial T1 with contrast | Prosencephalon<br>Axial T1 with contrast | Prosencephalon<br>Axial T1 with contrast |
| **Data documented** | | | | |
| Baseline characteristics | 50s / male / known melanoma | | | |
| Clinical examination | Focal epileptic seizure | No neurological deficit | No neurological deficit | Paraparesis |
| Imaging | Right parietal extra-axial lesion | New tumour, right paracentral gyrus | No tumour growth | Sup. frontal and paracentral gyrus |
| Surgery | | Gross total resection | | |
| Histopathology | | Melanoma metastasis | | |
| Therapy beyond surgery | | | Radiotherapy 30Gy / Vemurafenib | Cisplatin / Temozolomide |
| Follow-up | | | Stable disease | Progression-free survival 12 months |

**C** Glioblastoma, IDH-wildtype, CNS WHO grade 4

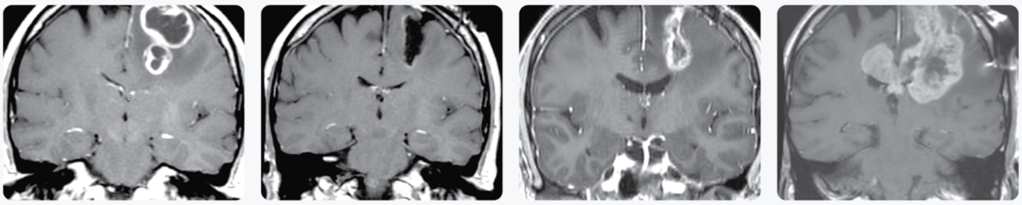

| **Encounters** | First visit<br>preoperative | First visit<br>postoperative | 8-month FU<br>control visit | 17-month FU<br>control visit |
| --- | --- | --- | --- | --- |
| | Prosencephalon<br>Coronal T1 with contrast | Prosencephalon<br>Coronal T1 with contrast | Prosencephalon<br>Coronal T1 with contrast | Prosencephalon<br>Coronal T1 with contrast |
| **Data documented** | | | | |
| Baseline characteristics | 40s / male / no prior diagnosis | | | |
| Clinical examination | Aphasia, right-sided hemiparesis | Hemiparesis improved | Epileptic seizure | No neurological deficit |
| Imaging | Left superior frontal gyrus<br>Anatomical Stage 1, subgyral | Tumour remnants at resection margin | Tumour progression<br>Anatomical Stage 2 | Central corpus callosum infiltration<br>Anatomical Stage 3 |
| Surgery | | Non-ontogenetically tailored resection | | |
| Histopathology | | Glioblastoma, IDH-wildtype,<br>CNS WHO grade 4 | | |
| Therapy beyond surgery | | | Radiotherapy 60Gy / Temozolomide | Lomustine / Bevacizumab |
| Follow-up | | | Progression-free survival 8 months | Time to next progression 9 months |

**Supplementary File 4 Illustrative cases.** Three representative patients illustrate how the CTADb documents the disease course across all dimensions. Each panel follows one patient from the first visit through selected follow-up encounters. For each encounter, a representative MRI is shown together with the data documented in each dimension. (**A**) Atypical meningioma, CNS WHO grade 2. A right frontal convexity meningioma, attributed to neural crest-derived meninges, was resected (Simpson grade IV). During follow-up, radiotherapy (60 Gy) and $^{177}$Lu-DOTATATE were administered; progression nevertheless occurred after 38 months and was treated by re-resection (Simpson grade IV), followed by further progression 3 months later. (**B**) Melanoma metastasis. A right parietal dural melanoma metastasis was resected completely, while postoperative imaging revealed a new lesion in the right paracentral gyrus. Under radiotherapy and vemurafenib the disease remained stable at 5 months, before new lesions emerged in the right superior frontal and bilateral paracentral gyri at 12 months. (**C**) Glioblastoma, IDH-wildtype, CNS WHO grade 4. A patient with a left glioblastoma in the superior frontal gyrus confined to its radial unit (Anatomical Stage 1, subgyral) underwent a resection that was not ontogenetically tailored, leaving residual tumour at the resection margin. The tumour progressed after 8 months despite radiotherapy and temozolomide, with new subventricular spread (Anatomical Stage 2), and progressed further at 17 months with central corpus callosum infiltration (Anatomical Stage 3). All cases are illustrative and do not provide evidence of treatment efficacy. FU, follow-up; $^{177}$Lu-DOTATATE, lutetium-177-labelled DOTA-octreotate.
